# Social Determinants of Health and Alcohol-Associated Hepatitis in the All of Us Research Program

**DOI:** 10.64898/2026.12.19.26371017

**Authors:** Chenxi Xiong, Haining Wang, Shihui Jiang, Yanfei Wang, Xiang Liu, Wanzhu Tu, Dongbing Lai, Qianqian Song, Baijian Yang, Suthat Liangpunsakul, Jing Su

**Affiliations:** School of Applied and Creative Computing, Purdue University, West Lafayette, Indiana, USA; Department of Biostatistics and Health Data Science, Indiana University School of Medicine, Indianapolis, Indiana, USA; Department of Health Outcomes and Biomedical Informatics, College of Medicine, University of Florida, Gainesville, Florida, USA; Department of Medical and Molecular Genetics, Center for Computational Biology and Bioinformatics, Indiana University School of Medicine, Indianapolis, Indiana, USA; Division of Gastroenterology and Hepatology, Department of Medicine, Indiana University School of Medicine, Indianapolis, Indiana, USA; Department of Biochemistry and Molecular Biology, Indiana University School of Medicine, Indianapolis, Indiana, USA; Roudebush Veterans Administration Medical Center, Indianapolis, Indiana, USA

**Keywords:** Alcohol-associated hepatitis, AUDIT-C, Social determinants of health, Polygenic score, Alcohol use disorder, Health disparities

## Abstract

**Importance:** Alcohol-associated hepatitis (AH) is a severe form of alcohol-associated liver disease, but its association with social determinants of health is poorly characterized.

**Objective:** To evaluate associations of social determinants with incident AH after accounting for drinking behavior, and of alcohol use disorder–related polygenic scores with AH in ancestry-matched analyses.

**Design:** Cohort study; follow-up ended July 1, 2022 (median [IQR], 3.0 [2.4-3.6] years). Data were analyzed from October 2023 to December 2026.

**Setting:** US All of Us Research Program (version 7).

**Participants:** Adults enrolled from 2017 through 2022 with electronic health record and lifestyle survey data and no AH before enrollment.

**Exposures:** Social determinants at enrollment (insurance, education, disability, employment, income, housing, and housing stability) and 4 alcohol use disorder–related polygenic scores. Social determinant models adjusted for high-risk drinking (Alcohol Use Disorders Identification Test–Consumption [AUDIT-C] score ≥5 for men, ≥4 for women; thresholds selected in this cohort), demographics, and comorbidities.

**Main Outcomes and Measures:** Incident AH (diagnosis code 571.1 or K70.1), adjusted hazard ratios (aHRs).

**Results:** Among 253,432 participants (median [IQR] age, 55 [39-66] years; 153,684 [60.6%] women), 249 developed AH. High-risk drinking had the strongest association with AH (aHR, 13.06 [95% CI, 9.56-17.84]). The aHRs (95% CIs) for adverse social determinants, each modeled separately, were 4.36 (2.83-6.70) for Medicaid coverage and 4.05 (2.35-6.96) for no insurance vs employer-sponsored insurance, 3.97 (2.63-5.98) for income below $10,000 vs $35,000-$100,000, 6.89 (4.44-10.68) for other housing arrangements vs owning, and 3.02 (2.13-4.28) for unemployment vs employment. Of 4 polygenic scores, 2 were nominally associated with AH in European-ancestry participants (aHRs [95% CIs], 1.30 [1.04-1.63] and 1.46 [1.16-1.84]). One (1.46) remained significant after false discovery rate correction. Associations in African-ancestry participants were not significant.

**Conclusions and Relevance:** Adverse social determinants were associated with AH after adjustment for drinking behavior, demographics, and comorbidities, with aHRs for the highest-risk insurance, income, and housing categories approaching or exceeding the highest comorbidity aHR. Of 4 polygenic scores, 2 were nominally associated with AH in European-ancestry participants, whereas associations in African-ancestry participants were imprecise. Assessing social risk alongside alcohol screening may clarify AH risk.

**KEY POINTS:** *Question:* How are social determinants of health (SDoH) associated with incident alcohol-associated hepatitis (AH) after accounting for drinking behavior in US adults?

*Findings:* In this cohort study of 253,432 adults, Medicaid coverage, no insurance, very low income, other housing arrangements, and unemployment had significantly higher AH hazards (3 to 7 times) after adjustment for high-risk drinking, demographics, and comorbidities. Of 4 alcohol use disorder–related polygenic scores, 2 were nominally associated with AH in European-ancestry participants; associations in African-ancestry participants were not significant.

*Meaning:* Adverse SDoH remained associated with AH after accounting for drinking behavior and warrant evaluation alongside alcohol screening.

## INTRODUCTION

Alcohol-associated liver disease (ALD) contributes substantially to liver-related morbidity and mortality in the United States and worldwide.^1–3^ Alcohol-associated hepatitis (AH) is among its most severe forms, characterized by hepatic inflammation and high short-term mortality.^4–6^ In the United States, the prevalence of any and heavy alcohol use rose from 2018 to 2020 and remained elevated in 2022,^7^ and moderate to severe alcohol use disorder (AUD) became more common during the COVID-19 pandemic.^8^ Identifying factors associated with AH development is therefore a research priority.

Studies of ALD, which includes AH, have relied on single-center and multicenter registries, clinical trials, and large administrative databases. Alcohol use is often documented inconsistently in these sources, and administrative databases may lack socioeconomic information.^9^ US data on racial and ethnic differences in ALD are mostly cross-sectional and of poor or fair quality.^10^ These shortcomings limit what is known about how behavioral, social, clinical, and genetic factors are associated with incident AH.

Because AH results from heavy alcohol use, other risk factors for AH should be interpreted in the context of drinking behavior. The Alcohol Use Disorders Identification Test–Consumption (AUDIT-C) is a validated screen for unhealthy alcohol use,^11,12^ but its gender-specific thresholds have seldom been evaluated against clinical outcomes in large longitudinal cohorts. In a Veterans Affairs cohort, AUDIT-C scores of 5 or higher were associated with new-onset liver disease in men.^13^ Standard thresholds were developed to screen for unhealthy drinking in primary care^14^ and were not designed to discriminate the risk of specific diseases such as AH. Interpretation of self-reported intake may also be complicated when drinking behavior changes after an AUD diagnosis.

Social determinants of health (SDoH), including low income, food insecurity, and limited health care access, have been associated with ALD^15^ and, among people who drink heavily, with higher alcohol consumption.^16^ Lower socioeconomic status has been associated in Scotland and England with more alcohol-attributable hospital admissions and deaths at similar reported consumption^17,18^ and in Denmark with higher ALD incidence.^19^ In 1 Minnesota county, patients of lower socioeconomic status accounted for a growing share of incident AH cases,^20^ and in All of Us, social disadvantage was associated with prevalent liver conditions.^21,22^ Whether adverse SDoH are associated with incident AH after accounting for drinking behavior and comorbidities is unclear.

Genetic susceptibility also contributes to cirrhosis risk among heavy drinkers.^23–25^ Polygenic scores (PGS) capture inherited predisposition to complex traits,^26^ including AUD-related traits, particularly among individuals of European ancestry.^27^ Whether AUD-related PGS are associated with AH, especially in other ancestry groups, is uncertain.

The All of Us Research Program integrates electronic health records (EHR), behavioral and SDoH surveys, and genomic data from a large, diverse US population.^28,29^ Combining these 3 data types, we aimed to (1) quantify associations of SDoH with incident AH after accounting for survey-reported drinking behavior, demographic characteristics, and EHR-recorded comorbidities and (2) evaluate associations of previously published AUD-related PGS with AH in ancestry-matched analyses. We hypothesized that adverse SDoH would remain associated with AH after adjustment for drinking behavior and comorbidities and that AUD-related PGS would be more strongly associated with incident AH in European-ancestry individuals than in others.

## METHODS

### Study Population

We used data from the All of Us Research Program, a longitudinal US cohort.^29^ The analysis used the Controlled Tier v7 curated data repository (release C2022Q4R13), with data through July 1, 2022, and 413,457 participants.

We excluded participants without EHR condition data, those who did not complete the lifestyle survey containing AUDIT-C–equivalent questions, and those with AH on or before enrollment (Supplement eFigure 1). Prevalent AH was excluded to limit reverse causation, because affected participants may have modified their drinking before survey completion. The final cohort included 253,432 participants enrolled from 2017 through 2022 (Table 1 and Supplement eTable 1).

**Table 1.**
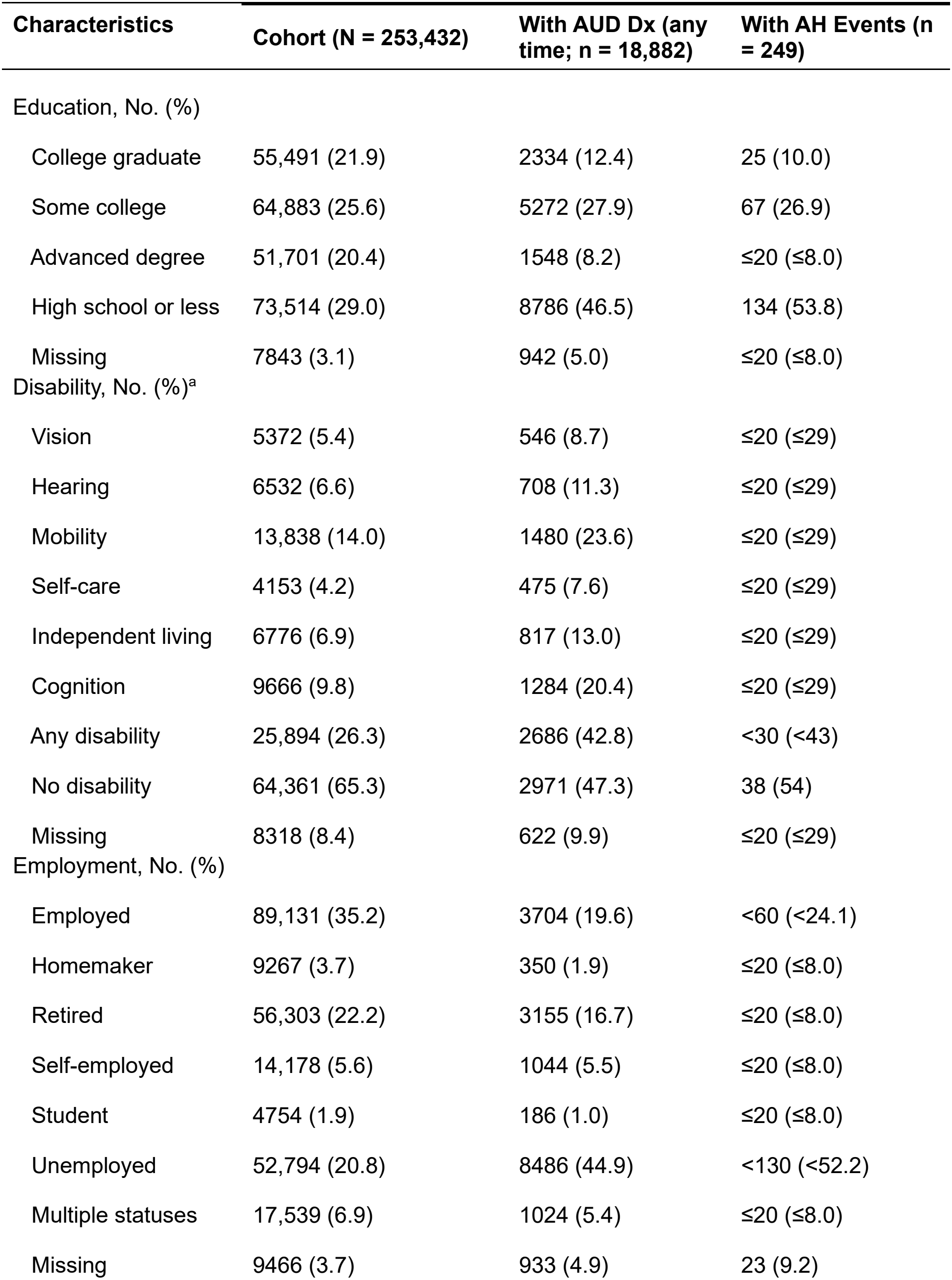
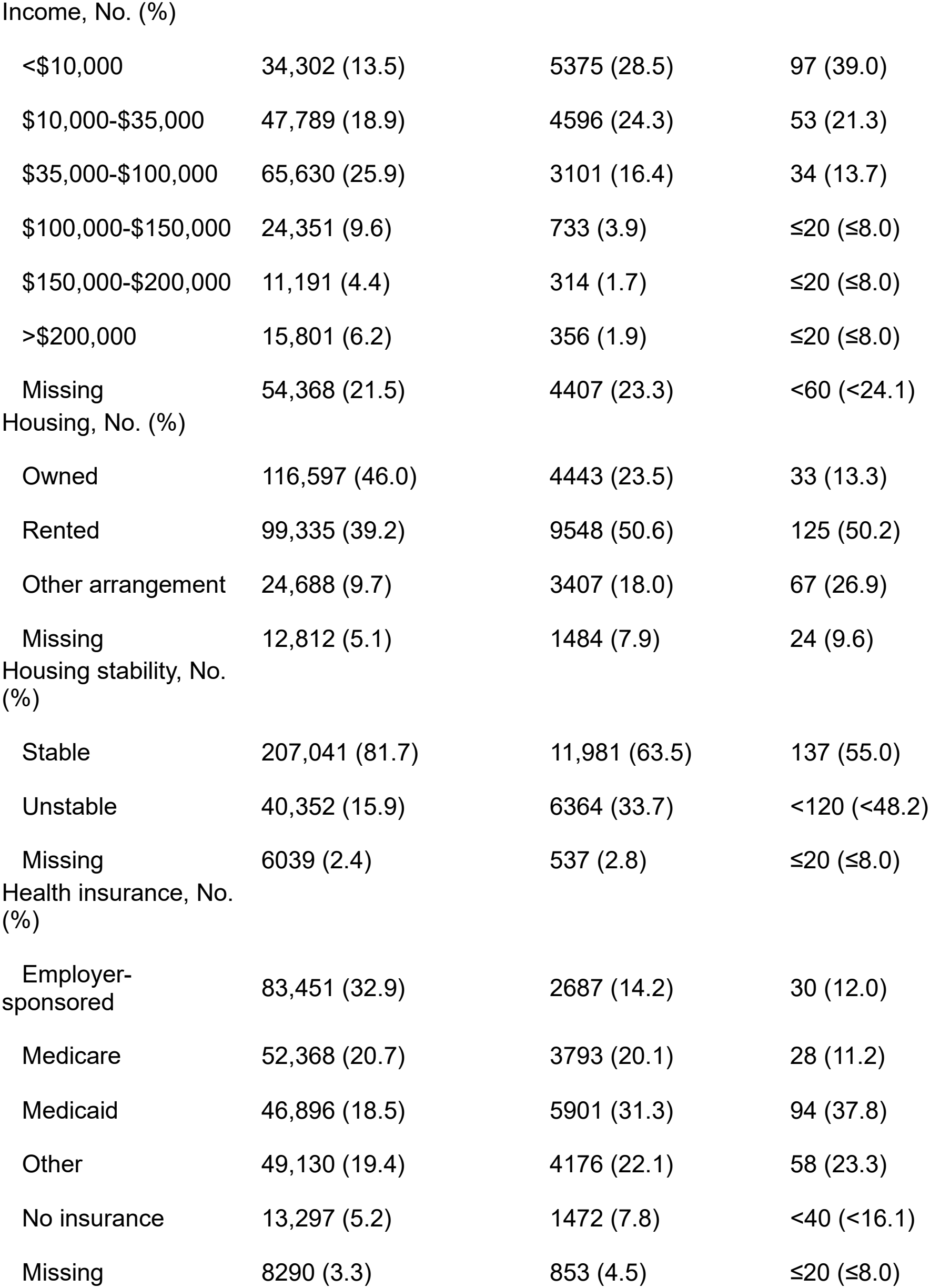
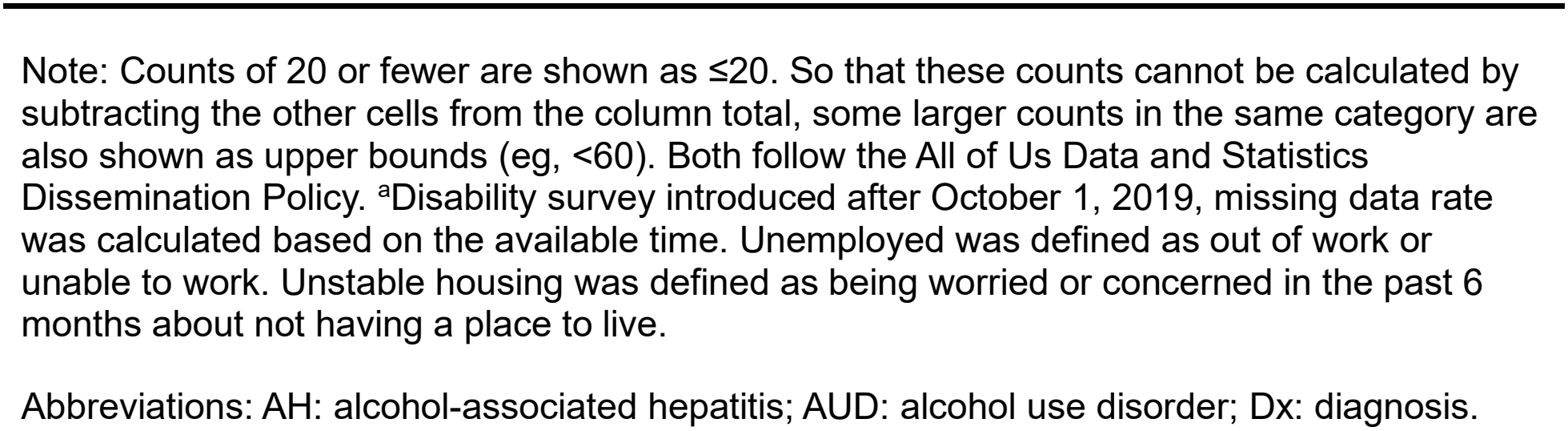
Social Determinants of Health in the Clinical Cohort.

| **Characteristics** | **Cohort (N = 253,432)** | **With AUD Dx (any time; n = 18,882)** | **With AH Events (n = 249)** |
|---|---|---|---|
| Education, No. (%) |  |  |  |
| College graduate | 55,491 (21.9) | 2334 (12.4) | 25 (10.0) |
| Some college | 64,883 (25.6) | 5272 (27.9) | 67 (26.9) |
| Advanced degree | 51,701 (20.4) | 1548 (8.2) | ≤20 (≤8.0) |
| High school or less | 73,514 (29.0) | 8786 (46.5) | 134 (53.8) |
| Missing | 7843 (3.1) | 942 (5.0) | ≤20 (≤8.0) |
| Disability, No. (%)<sup>a</sup> |  |  |  |
| Vision | 5372 (5.4) | 546 (8.7) | ≤20 (≤29) |
| Hearing | 6532 (6.6) | 708 (11.3) | ≤20 (≤29) |
| Mobility | 13,838 (14.0) | 1480 (23.6) | ≤20 (≤29) |
| Self-care | 4153 (4.2) | 475 (7.6) | ≤20 (≤29) |
| Independent living | 6776 (6.9) | 817 (13.0) | ≤20 (≤29) |
| Cognition | 9666 (9.8) | 1284 (20.4) | ≤20 (≤29) |
| Any disability | 25,894 (26.3) | 2686 (42.8) | <30 (<43) |
| No disability | 64,361 (65.3) | 2971 (47.3) | 38 (54) |
| Missing | 8318 (8.4) | 622 (9.9) | ≤20 (≤29) |
| Employment, No. (%) |  |  |  |
| Employed | 89,131 (35.2) | 3704 (19.6) | <60 (<24.1) |
| Homemaker | 9267 (3.7) | 350 (1.9) | ≤20 (≤8.0) |
| Retired | 56,303 (22.2) | 3155 (16.7) | ≤20 (≤8.0) |
| Self-employed | 14,178 (5.6) | 1044 (5.5) | ≤20 (≤8.0) |
| Student | 4754 (1.9) | 186 (1.0) | ≤20 (≤8.0) |
| Unemployed | 52,794 (20.8) | 8486 (44.9) | <130 (<52.2) |
| Multiple statuses | 17,539 (6.9) | 1024 (5.4) | ≤20 (≤8.0) |
| Missing | 9466 (3.7) | 933 (4.9) | 23 (9.2) |
| Income, No. (%) |  |  |  |
| <\$10,000 | 34,302 (13.5) | 5375 (28.5) | 97 (39.0) |
| \$10,000-\$35,000 | 47,789 (18.9) | 4596 (24.3) | 53 (21.3) |
| \$35,000-\$100,000 | 65,630 (25.9) | 3101 (16.4) | 34 (13.7) |
| \$100,000-\$150,000 | 24,351 (9.6) | 733 (3.9) | ≤20 (≤8.0) |
| \$150,000-\$200,000 | 11,191 (4.4) | 314 (1.7) | ≤20 (≤8.0) |
| >\$200,000 | 15,801 (6.2) | 356 (1.9) | ≤20 (≤8.0) |
| Missing | 54,368 (21.5) | 4407 (23.3) | <60 (<24.1) |
| Housing, No. (%) |  |  |  |
| Owned | 116,597 (46.0) | 4443 (23.5) | 33 (13.3) |
| Rented | 99,335 (39.2) | 9548 (50.6) | 125 (50.2) |
| Other arrangement | 24,688 (9.7) | 3407 (18.0) | 67 (26.9) |
| Missing | 12,812 (5.1) | 1484 (7.9) | 24 (9.6) |
| Housing stability, No. (%) |  |  |  |
| Stable | 207,041 (81.7) | 11,981 (63.5) | 137 (55.0) |
| Unstable | 40,352 (15.9) | 6364 (33.7) | <120 (<48.2) |
| Missing | 6039 (2.4) | 537 (2.8) | ≤20 (≤8.0) |
| Health insurance, No. (%) |  |  |  |
| Employer-sponsored | 83,451 (32.9) | 2687 (14.2) | 30 (12.0) |
| Medicare | 52,368 (20.7) | 3793 (20.1) | 28 (11.2) |
| Medicaid | 46,896 (18.5) | 5901 (31.3) | 94 (37.8) |
| Other | 49,130 (19.4) | 4176 (22.1) | 58 (23.3) |
| No insurance | 13,297 (5.2) | 1472 (7.8) | <40 (<16.1) |
| Missing | 8290 (3.3) | 853 (4.5) | ≤20 (≤8.0) |

Note: Counts of 20 or fewer are shown as ≤20. So that these counts cannot be calculated by subtracting the other cells from the column total, some larger counts in the same category are also shown as upper bounds (eg, <60). Both follow the All of Us Data and Statistics Dissemination Policy. <sup>a</sup>Disability survey introduced after October 1, 2019, missing data rate was calculated based on the available time. Unemployed was defined as out of work or unable to work. Unstable housing was defined as being worried or concerned in the past 6 months about not having a place to live.
Abbreviations: AH: alcohol-associated hepatitis; AUD: alcohol use disorder; Dx: diagnosis.

The All of Us Institutional Review Board approved the program, and all participants provided electronic informed consent. This board also determined that research using Controlled Tier data does not constitute human subjects research under 45 CFR 46 and that individual projects do not require its review (protocol 2021-02-TN-001). This analysis used deidentified Controlled Tier data through the All of Us Researcher Workbench under the Data Use and Registration Agreement. The study followed the Strengthening the Reporting of Observational Studies in Epidemiology (STROBE) reporting guideline.

### Assessment of Risk Factors

Demographic characteristics (age, gender identity, race, and ethnicity) were obtained from baseline surveys. Race and ethnicity were self-reported in the Basics survey. They were assessed to describe the cohort and were included as covariates because AH risk may differ by race and ethnicity. Comorbidities were identified from International Classification of Diseases, Ninth Revision, Clinical Modification (ICD-9-CM) and Tenth Revision, Clinical Modification (ICD-10-CM) codes recorded at any time in the EHR for 17 of the 19 Charlson Comorbidity Index conditions and grouped into 11 categories (Supplement eTable 2). The 2 liver disease conditions were excluded because they overlap with the outcome. SDoH measures from the Basics survey included insurance, education, employment (unemployed included those unable to work), household income, housing status and stability, and disability defined using the Centers for Disease Control and Prevention Disability and Health Data System framework.^30^ Drinking behavior was assessed using enrollment lifestyle survey questions equivalent to the 3-item AUDIT-C.^12,31^ Lifetime abstainers were classified as not high-risk, and participants whose drinking risk could not be determined were modeled as a separate category (Supplement eMethods). Four previously published AUD-related PGS were generated for participants with genomic data following All of Us genotyping and quality-control protocols.^32^ The scores are labeled Lai 2022 (March),^33^ Lai 2022 (July),^27^ Lai 2024,^34^ and Saunders 2022.^35^

### Primary Outcome

The primary outcome was incident AH, defined as the first documented AH diagnosis (ICD-9-CM code 571.1 or ICD-10-CM codes K70.1, K70.10, or K70.11) after enrollment. Enrollment (time zero) was defined as the date the Basics survey was first completed. Follow-up extended from enrollment to the earliest of AH diagnosis, death, or administrative censoring on July 1, 2022.

### Statistical Analysis

Cox proportional hazards regression was used to estimate hazard ratios (HRs) and 95% CIs. The base model included high-risk drinking, age category, gender, race, ethnicity, and the 11 comorbidity categories (eMethods). High-risk drinking was defined as an AUDIT-C score at or above a gender-specific threshold. Candidate thresholds (scores 2-8) were evaluated in base models fitted separately by gender (Figure 1C), and the threshold with the highest apparent (in-sample) Harrell C-statistic was selected.^36^ This data-driven selection was exploratory, and the C-statistics were not optimism-corrected or externally validated. In an exploratory analysis, unadjusted odds ratios (ORs) for an AUD diagnosis recorded before enrollment (eMethods) were compared for the selected thresholds and the standard screening thresholds (≥4 for men and ≥3 for women).^14^

**Figure 1.**
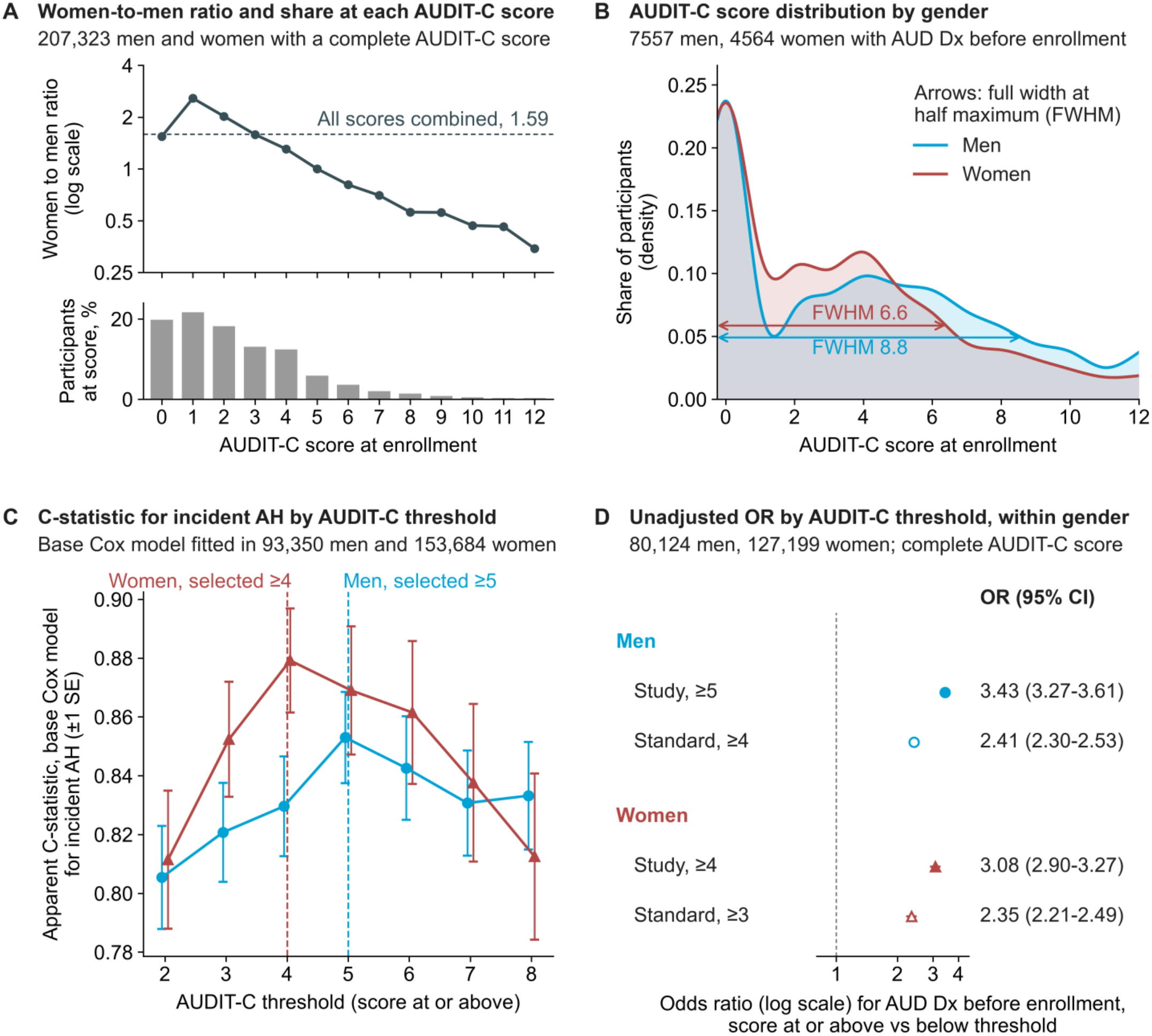
Gender Differences in Drinking Behavior and Gender-Specific AUDIT-C Thresholds for Alcohol-Associated Hepatitis. (A) Women-to-men ratio at each AUDIT-C score (upper plot, log scale; dashed line, ratio across all scores, 1.59) and percentage of participants at each score (lower plot) among the 207,323 men and women with a complete AUDIT-C score. (B) Distribution of AUDIT-C scores among participants with an AUD diagnosis recorded before enrollment and a complete AUDIT-C score (7557 men and 4564 women), shown as smoothed proportions of participants at each score. Arrows indicate the full width at half maximum (FWHM), with the half maximum taken from the secondary peak, which represents current drinkers. In both groups, the curve stayed above the half maximum from its left end, so each FWHM extends from the left end of the plotted curve to the score at which the curve fell below the half maximum. (C) Apparent Harrell C-statistic of the base Cox model for incident AH at each candidate threshold (scores 2-8), fitted separately in men (n = 93,350) and women (n = 153,684). Participants at or above a threshold were classified as having high-risk drinking, and participants whose drinking risk could not be determined were modeled as a separate category (eMethods). Error bars indicate ±1 SE; dashed lines indicate the thresholds with the highest C-statistic, which define high-risk drinking elsewhere in this study. (D) Exploratory comparison of the selected (study) thresholds with the standard screening thresholds (≥4 for men and ≥3 for women) among the participants in panel A: unadjusted ORs for an AUD diagnosis recorded before enrollment, comparing participants scoring at or above vs below each threshold. Error bars indicate 95% CIs. Panels A, B, and D exclude lifetime abstainers, who were not asked the AUDIT-C questions. Abbreviations: AH: alcohol-associated hepatitis; AUD: alcohol use disorder; AUDIT-C: Alcohol Use Disorders Identification Test–Consumption; CI: confidence interval; Dx: diagnosis; FWHM: full width at half maximum; OR: odds ratio; SE: standard error.

Each SDoH variable was then added separately to the base model to limit model complexity. In an exploratory analysis, a separate model added enrollment period (2018 or earlier, half-years of 2019-2021, and January-June 2022) to the base model. Each PGS was evaluated in ancestry groups for which it was developed (eMethods), in ancestry-stratified Cox models adjusted for age, gender, and the first 3 ancestry principal components. HRs were estimated per 1-unit increase in PGS, median-centered and scaled by median absolute deviation (×1.4826) within each ancestry group.

Statistical significance was defined as 2-sided *P <* .05. To account for multiple testing, Benjamini-Hochberg false discovery rate (FDR) q values were computed separately for the SDoH associations (27 tests) and the PGS associations (5 tests) (Supplement eTable 3). In an AUDIT-C complete-case sensitivity analysis, participants whose drinking risk could not be determined or was determined from partial AUDIT-C responses were excluded (Supplement eTable 4). In a baseline-comorbidity sensitivity analysis, comorbidities were restricted to diagnoses first recorded on or before enrollment (eMethods; Supplement eTable 5). Unadjusted HRs for high-risk drinking, SDoH, and enrollment period are reported in Supplement eTable 6. Analyses were performed with R version 4.5.3 (R Foundation for Statistical Computing) and the survival package, version 3.8.6. Data were analyzed from October 2023 to December 2026.

## RESULTS

The cohort included 253,432 participants (median [IQR] age, 55 [39-66] years; 153,684 [60.6%] women; 48,673 [19.2%] Black, 140,140 [55.3%] White, and 64,619 [25.5%] other or unknown race; 47,574 [18.8%] Hispanic). During a median (IQR) follow-up of 3.0 (2.4-3.6) years (697,594 person-years; incidence rate, 35.7 per 100,000 person-years), 249 participants developed AH.

Participants with an AUD diagnosis recorded at any time and those who developed AH had adverse SDoH more often than the full cohort (Table 1). A high school education or less was reported by 29.0% of the cohort, 46.5% of participants with an AUD diagnosis, and 53.8% of those with AH. The corresponding proportions were 13.5%, 28.5%, and 39.0% for household income below $10,000; 9.7%, 18.0%, and 26.9% for housing other than owning or renting; and 18.5%, 31.3%, and 37.8% for Medicaid coverage.

Unemployment was more common among participants with an AUD diagnosis (44.9% vs 20.8% in the cohort) and among those with AH.

### Gender Differences in Drinking Behavior and Gender-Specific AUDIT-C Thresholds

AUDIT-C scores differed by gender. Among the 207,323 men and women with a complete AUDIT-C score (women-to-men ratio, 1.59), women outnumbered men at scores 0 to 4 (ratio, 1.3-2.6), the 2 groups were similar in size at a score of 5, and men outnumbered women at scores 6 to 12 (ratio, 0.3-0.8) (Figure 1A). Most of these participants (85%) scored 0 to 4.

Gender differences were also present among participants with an AUD diagnosis recorded before enrollment (7557 men and 4564 women with complete scores): men’s scores were more widely spread than women’s (full width at half maximum, 8.8 vs 6.6; 33% wider) (Figure 1B). Scores were bimodal in both groups, with one peak at a score of 0 and a second, broader peak near 4.

Among the candidate gender-specific AUDIT-C thresholds, scores ≥5 for men and ≥4 for women gave the highest apparent base model C-statistic for incident AH (men, 0.853; women, 0.879), compared with 0.830 and 0.852 at the standard screening thresholds (≥4 for men and ≥3 for women) (Figure 1C). In an exploratory comparison, scoring at or above the selected thresholds was more strongly associated with an AUD diagnosis recorded before enrollment than scoring at or above the standard thresholds (men: OR, 3.43 vs 2.41; women: OR, 3.08 vs 2.35) (Figure 1D).

### Adjustment Variables: High-Risk Drinking, Demographics, and Comorbidities

In the base model, on which all SDoH models were built, high-risk drinking defined by the selected thresholds had the largest adjusted hazard ratio (aHR, 13.06 [95% CI, 9.56-17.84]), and peptic ulcer disease had the strongest association among comorbidities (aHR, 4.04 [95% CI, 2.80-5.84]) (Supplement eFigure 2).

### Health Disparities in AH Risk Across Social Determinants of Health

Each of 13 SDoH variables across 7 domains was added separately to the base model (Figure 2).

**Figure 2.**
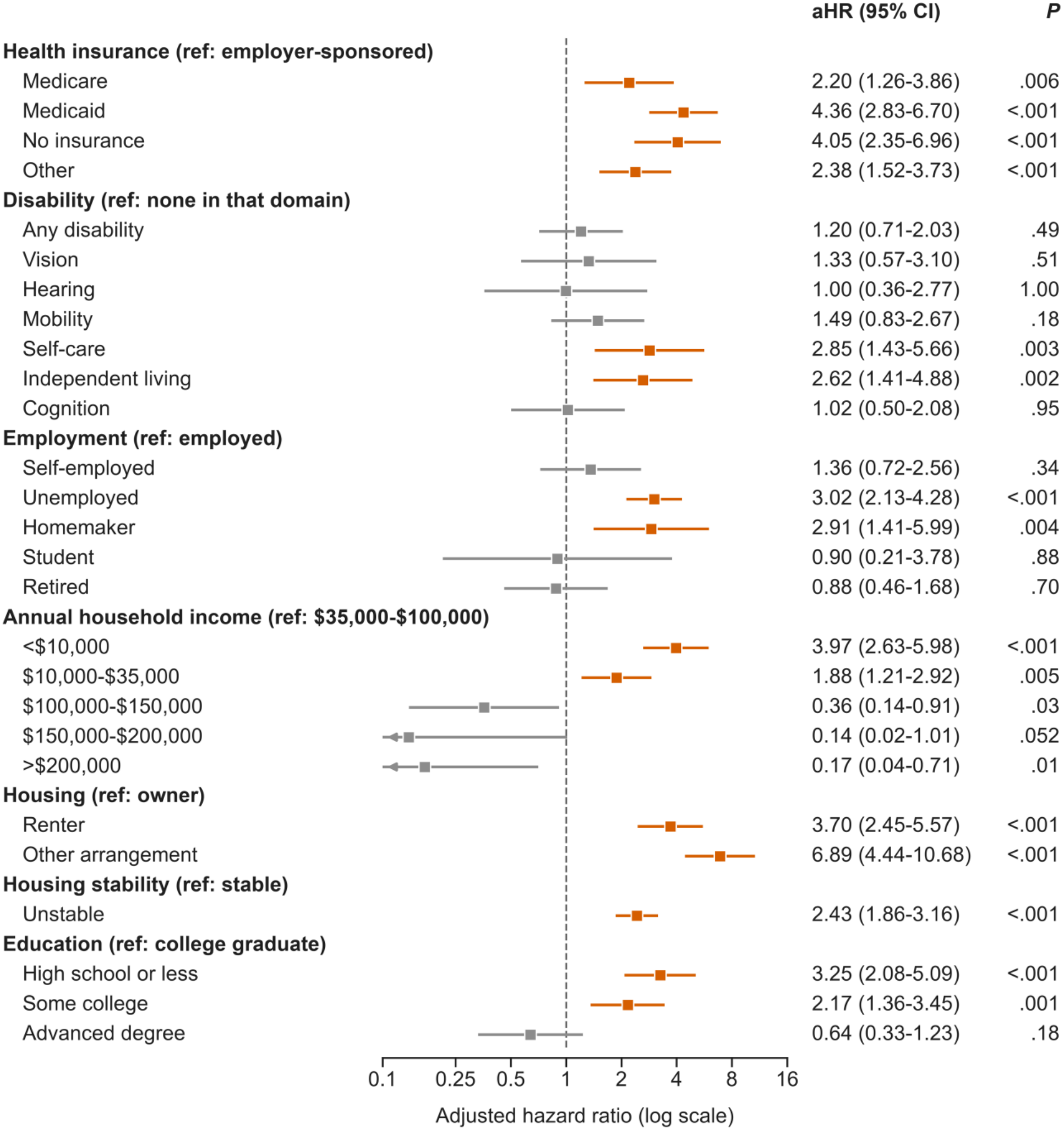
Associations Between Social Determinants of Health and Incident Alcohol-Associated Hepatitis: Adjusted Forest Plot. Forest plot displaying adjusted hazard ratios (aHRs) and 95% confidence intervals (CIs) for the association between social determinants of health (SDoH) domains and incident AH. Each SDoH variable (insurance status, educational attainment, disability status [6 domains and any disability], employment status, household income, housing status, and housing stability) was added separately to the base model. The reference group for each categorical variable is indicated on the plot; missing categories and the multiple employment status category were included in the models but are not shown. Unemployed was defined as out of work or unable to work. Unstable housing was defined as being worried or concerned in the past 6 months about not having a place to live. Estimates with a higher hazard of AH that are reported in the text are shown in orange, and all other estimates, regardless of statistical significance, are shown in gray. Arrowheads indicate CIs that extend beyond the axis range. Estimates to the right of the null line (aHR = 1.0) indicate increased risk of incident AH; estimates to the left indicate decreased risk. Abbreviations: AH: alcohol-associated hepatitis; aHR: adjusted hazard ratio; CI: confidence interval; SDoH: social determinants of health.

Compared with employer-sponsored insurance, all other insurance categories were associated with significantly higher AH risk (aHR range, 2.20-4.36; all *P* ≤ .006), with the highest aHRs for Medicaid coverage (4.36 [95% CI, 2.83-6.70]) and no insurance (4.05 [95% CI, 2.35-6.96]). Among disability domains, impairments in self-care (aHR, 2.85 [95% CI, 1.43-5.66]) and independent living (aHR, 2.62 [95% CI, 1.41-4.88]) were significantly associated with incident AH. Unemployed participants (aHR, 3.02 [95% CI, 2.13-4.28]) and homemakers (aHR, 2.91 [95% CI, 1.41-5.99]) had adjusted hazards approximately 3 times those of employed participants. Participants with household income below $10,000 (aHR, 3.97 [95% CI, 2.63-5.98]) or $10,000 to $35,000 (aHR, 1.88 [95% CI, 1.21-2.92]) had higher AH risk than those with $35,000 to $100,000. Compared with homeowners, renters (aHR, 3.70 [95% CI, 2.45-5.57]) and participants in other housing arrangements (aHR, 6.89 [95% CI, 4.44-10.68]; the highest of any SDoH category) had higher adjusted hazards. Participants reporting unstable vs stable housing had higher AH risk (aHR, 2.43 [95% CI, 1.86-3.16]). Compared with college graduates, participants with a high school education or less (aHR, 3.25 [95% CI, 2.08-5.09]) and those with some college education (aHR, 2.17 [95% CI, 1.36-3.45]) had higher AH risk. All of these associations remained significant after FDR correction (eTable 3) and in the AUDIT-C complete-case analysis (eTable 4). The baseline-comorbidity sensitivity analysis yielded similar or stronger associations (eTable 5).

### Associations Between Enrollment Period and Incident AH

Compared with enrollment in 2018 or earlier, enrollment in the second half of 2021 (aHR, 2.33 [95% CI, 1.24-4.40]) and in January to June 2022 (aHR, 3.28 [95% CI, 1.57-6.85]) was associated with higher AH risk (Figure 3). Estimates for enrollment periods from 2019 through the first half of 2021 were not significant. The associations for late 2021 and 2022 persisted in the AUDIT-C complete-case analysis (eTable 4) and, with smaller aHRs, in the baseline-comorbidity sensitivity analysis (eTable 5).

**Figure 3.**
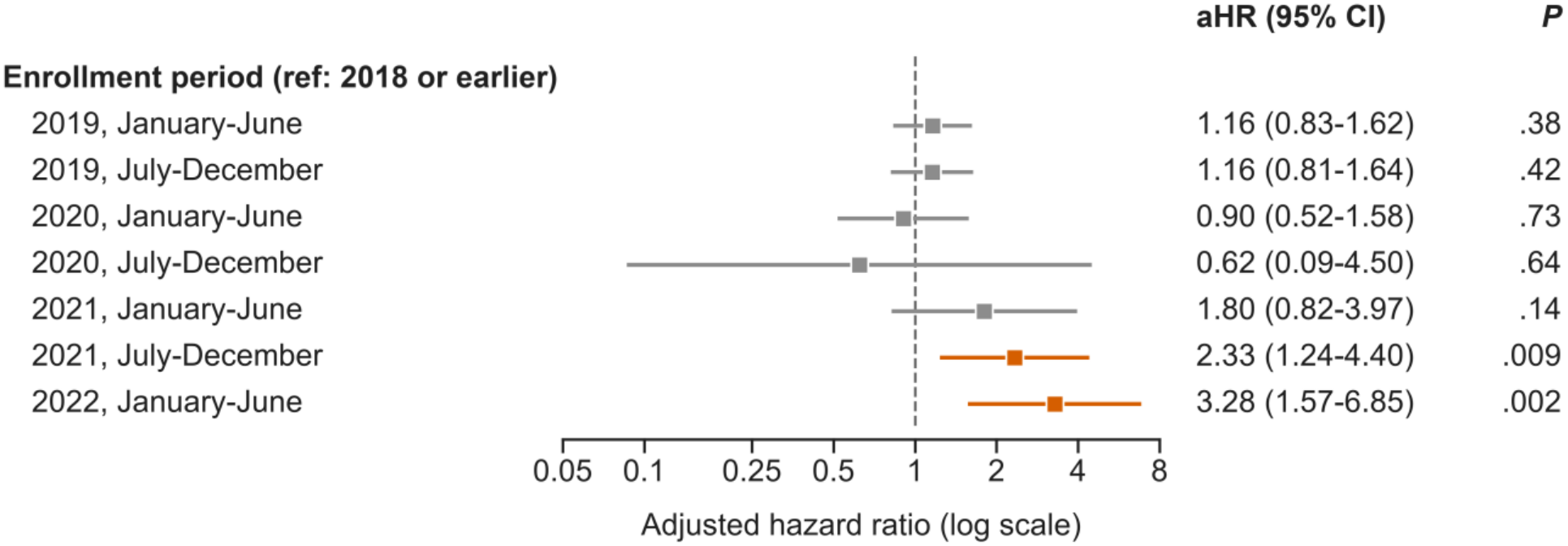
Associations Between Enrollment Period and Incident Alcohol-Associated Hepatitis: Adjusted Forest Plot. Forest plot displaying adjusted hazard ratios (aHRs) and 95% confidence intervals (CIs) for the association between enrollment period in the All of Us Research Program and incident AH risk, from the base model with enrollment period added. Enrollment period (2018 or earlier, half-years of 2019-2021, and January-June 2022) was treated as a categorical variable, with participants enrolled in 2018 or earlier serving as the reference group. Estimates with a higher hazard of AH that are reported in the text are shown in orange, and all other estimates are shown in gray. Estimates to the right of the null line (aHR = 1.0) indicate increased risk of incident AH relative to the reference enrollment period; estimates to the left indicate decreased risk. Abbreviations: AH: alcohol-associated hepatitis; aHR: adjusted hazard ratio; CI: confidence interval.

### Associations of AUD-Related Polygenic Scores With Incident AH

Four previously published AUD-related PGS^27,33–35^ were evaluated in 5 ancestry-matched analyses (3 in European-ancestry and 2 in African-ancestry participants; Figure 4). Two PGS, both in European-ancestry participants, were nominally associated with incident AH: the Lai 2022 (March) score (aHR, 1.30 [95% CI, 1.04-1.63]; P = .02) and the Lai 2024 score (aHR, 1.46 [95% CI, 1.16-1.84]; P = .001). The Lai 2022 (July) score in African-ancestry participants and the Saunders 2022 score in either ancestry group were not significantly associated with incident AH. After FDR correction, the Lai 2024 score remained significant, but the Lai 2022 (March) score did not (eTable 3).

**Figure 4.**
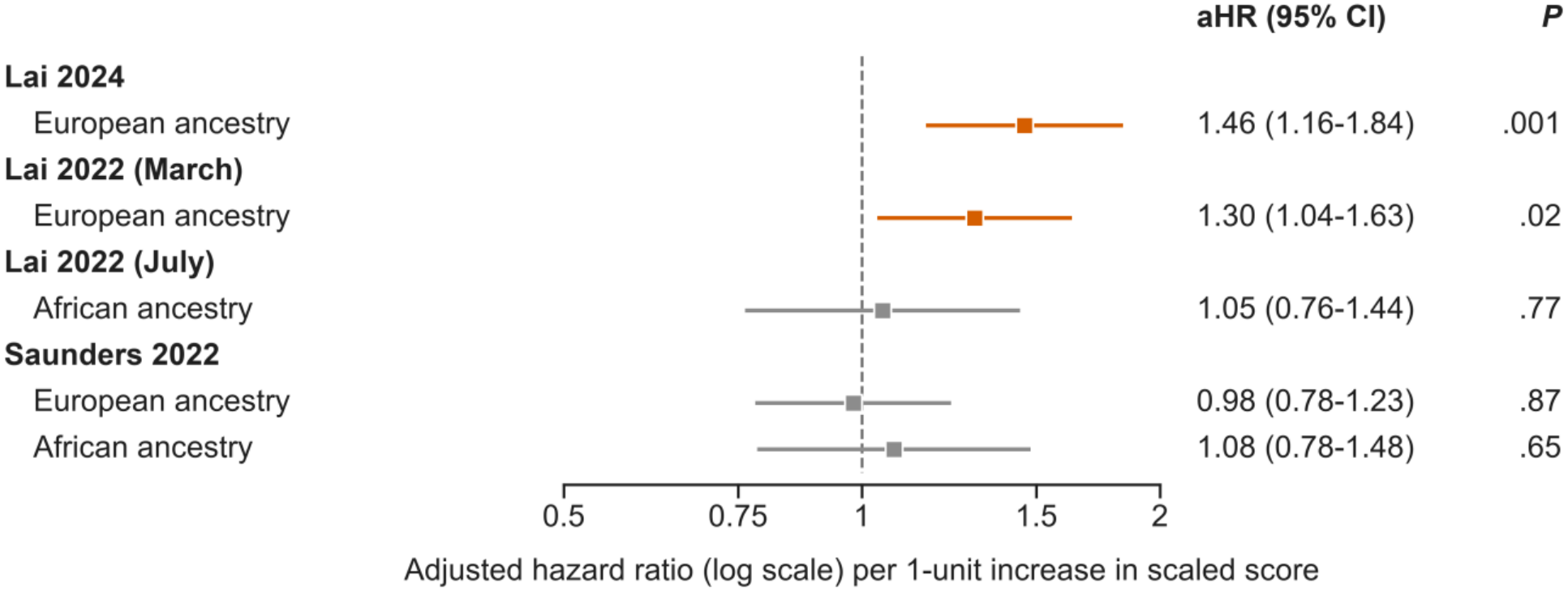
Ancestry-Stratified Associations Between AUD-Related Polygenic Scores and Incident Alcohol-Associated Hepatitis: Adjusted Forest Plot. Forest plot displaying adjusted hazard ratios (aHRs) and 95% confidence intervals (CIs) for the association between 4 previously published AUD-related polygenic scores (PGS) and incident AH, stratified by ancestry group. Each score was evaluated in ancestry groups for which it was developed. Models were adjusted for age, gender, and the first 3 ancestry principal components. Hazard ratios are expressed per 1-unit increase in each PGS, scaled within each ancestry group as (score − median)/MAD, with the MAD multiplied by 1.4826. Participants of East Asian ancestry were not analyzed because of too few events. Analyses were restricted to participants with available genomic data. Analyses included 105,883 European-ancestry participants for the Lai 2022 (March) and Saunders 2022 scores, 91,874 European-ancestry participants for the Lai 2024 score, and 38,161 African-ancestry participants for the Lai 2022 (July) and Saunders 2022 scores. Estimates with a higher hazard of AH that are reported in the text are shown in orange, and all other estimates are shown in gray. Estimates to the right of the null line (aHR = 1.0) indicate increased risk of incident AH per unit increase in PGS; estimates to the left indicate decreased risk. Abbreviations: AH: alcohol-associated hepatitis; aHR: adjusted hazard ratio; AUD: alcohol use disorder; CI: confidence interval; MAD: median absolute deviation; PGS: polygenic score.

## DISCUSSION

In this large, diverse cohort from the All of Us Research Program, high-risk drinking showed the strongest association with incident AH among the factors examined. Adverse SDoH, enrollment in late 2021 or 2022, and 2 of the 4 AUD-related PGS (both in European-ancestry participants) were each associated with AH in separate adjusted models. These findings point to social disparities in AH risk and possible ancestry disparities in PGS-based risk assessment.

Gender differences in drinking patterns support gender-specific AUDIT-C thresholds. The thresholds selected for AH were 1 point above the standard screening thresholds and were also more strongly associated with AUD diagnosis, consistent with standard thresholds having been designed to screen for unhealthy drinking rather than to identify disease risk. An AUD diagnosis recorded before enrollment did not reliably indicate current drinking, because some participants with this diagnosis reported little or no drinking and others reported drinking at harmful levels, so AH risk assessment needs a measure of current drinking.

Adverse SDoH remained associated with AH after adjustment for high-risk drinking, demographic characteristics, and 11 comorbidity categories. This finding extends to incident AH a pattern reported in Scottish and English cohorts, in which disadvantaged groups had more alcohol-attributable harm at similar consumption.^17,18^ Medicaid coverage, no insurance, very low income, and other housing arrangements had aHRs similar to or greater than that of peptic ulcer disease (aHR, 4.04), the comorbidity with the strongest association. These associations may reflect unmeasured structural factors, including limited access to preventive care, delays in hepatology services, food insecurity, and chronic psychosocial stress.

Underreporting of drinking among marginalized groups and residual confounding by drinking intensity may also contribute. Further research should evaluate whether asking patients about insurance, housing, and employment can help identify those who may benefit from early addiction counseling and hepatology referral.

Participants enrolled in late 2021 and 2022 had higher AH risk after adjustment for base model covariates. A rise in ALD had been anticipated^37^ and a rise in AH reported^38–40^ during the COVID-19 pandemic. Sustained alcohol exposure, deferred care, and concurrent changes in health care delivery are possible explanations that we could not assess.

Two AUD-related PGS were nominally associated with AH in European-ancestry participants. In African-ancestry participants, neither of the 2 scores developed for African-ancestry populations was significantly associated with AH. Because fewer events made the African-ancestry estimates less precise, this difference may partly reflect limited power. The predictive performance and clinical benefit of PGS must therefore be established across ancestrally diverse populations before clinical use. Otherwise, PGS-based risk assessment could add ancestry disparities to the social disparities in AH risk observed in this study.

Strengths of this study include its large, prospective, and racially diverse cohort; integration of EHR, genomic, and survey-reported drinking and SDoH data; exclusion of documented prevalent AH to support temporal ordering of exposures and outcome; evaluation of gender-specific AUDIT-C thresholds against a clinical outcome; and ancestry-matched evaluation of 4 previously published AUD-related PGS.

This study has limitations. First, alcohol use was self-reported and therefore subject to recall and social desirability bias. In addition, drinking risk could not be determined for 7.5% of participants because of incomplete AUDIT-C responses or gender recorded as other or unknown. Modeling these participants as a separate category may leave residual confounding, although the AUDIT-C complete-case analysis yielded similar results (eTable 4). Second, the small number of incident AH events limited precision in subgroup analyses, particularly the PGS analyses among participants of African ancestry. Third, because of the risk of overfitting, we modeled each SDoH variable separately, so the estimates are not mutually adjusted. Fourth, voluntary enrollment in the All of Us Research Program and intentional oversampling of underrepresented groups may limit generalizability to the broader US population. Fifth, prevalent AH was excluded only when it was documented in the EHR, so participants with undocumented AH at enrollment may have been included. Some incident cases may reflect disease already present. Sixth, AH was ascertained from unvalidated EHR diagnosis codes, so some cases may be misclassified. Coding may have varied across sites, and outcome capture may have differed by SDoH. Socially disadvantaged participants may have fewer health care contacts or receive care outside participating systems, increasing the likelihood that AH was missed. Such under-ascertainment would tend to bias associations toward the null, so the observed disparities may be conservative. However, diagnosis during emergency or inpatient care could partly offset this bias.

## CONCLUSIONS

In this US cohort, high-risk drinking showed the strongest association with incident AH. Adverse SDoH, including Medicaid coverage or no insurance, very low income, other housing arrangements, and unemployment, were associated with higher AH risk after adjustment for drinking behavior, demographics, and comorbidities. Several of these associations were similar in magnitude to or greater than the strongest comorbidity association. Of the 4 AUD-related PGS, 2 were nominally associated with incident AH in European-ancestry participants, whereas estimates in African-ancestry participants were imprecise. Future studies should assess SDoH jointly and include enough AH events to estimate PGS associations precisely across ancestry groups.

## Data Availability

This study used data from the All of Us Research Program's Controlled Tier Dataset v7 (C2022Q4R13), available to authorized users on the Researcher Workbench.

https://www.researchallofus.org/

## Author Contributions

Drs Liangpunsakul and Su had full access to all the data in the study and take responsibility for the integrity of the data and the accuracy of the data analysis.

*Concept and design: Su*, Liangpunsakul.

*Acquisition, analysis, or interpretation of data:* Xiong, H. Wang, Jiang, Y. Wang, Liu, Lai, Song, Yang.

*Drafting of the manuscript:* Xiong, Liangpunsakul, Su.

*Critical review of the manuscript for important intellectual content:* All authors.

*Statistical analysis:* Xiong, H. Wang, Tu, Su.

*Obtained funding:* Liangpunsakul, Su.

*Administrative, technical, or material support:* Tu, Lai, Song, Yang, Liangpunsakul, Su.

*Supervision:* Liangpunsakul, Su.

## Disclaimer

The content is solely the responsibility of the authors and does not necessarily represent the official views of the National Institutes of Health and the Department of Veterans Affairs.

## Additional Information

Claude Opus 5.5 and Claude Fable 5.2 (Anthropic) were used from October to December 2026 to assist with writing and troubleshooting analysis code and with editing the manuscript for clarity, concision, and consistency. The authors specified all analyses and reviewed, tested, and revised all AI-assisted code and text. AI was not used to generate or format references. The authors take responsibility for the integrity of the content generated.

## Additional Contributions

The All of Us Research Program is supported by the National Institutes of Health, Office of the Director: Regional Medical Centers: 1 OT2 OD026549; 1 OT2 OD026554; 1 OT2 OD026557; 1 OT2 OD026556; 1 OT2 OD026550; 1 OT2 OD 026552; 1 OT2 OD026553; 1 OT2 OD026548; 1 OT2 OD026551; 1 OT2 OD026555; IAA #: AOD 16037; Federally Qualified Health Centers: HHSN 263201600085U; Data and Research Center: 5 U2C OD023196; Biobank: 1 U24 OD023121; The Participant Center: U24 OD023176; Participant Technology Systems Center: 1 U24 OD023163; Communications and Engagement: 3 OT2 OD023205; 3 OT2 OD023206; and Community Partners: 1 OT2 OD025277; 3 OT2 OD025315; 1 OT2 OD025337; 1 OT2 OD025276. In addition, the All of Us Research Program would not be possible without the partnership of its participants.

## List of Abbreviations

AH: Alcohol-associated hepatitis
ALD: Alcohol-associated liver disease
aHR: Adjusted hazard ratio
AUD: Alcohol use disorder
AUDIT-C: Alcohol Use Disorders Identification Test–Consumption
CI: Confidence interval
EHR: Electronic health record
FDR: False discovery rate
FWHM: Full width at half maximum
HR: Hazard ratio
ICD-9-CM: International Classification of Diseases, Ninth Revision, Clinical Modification
ICD-10-CM: International Classification of Diseases, Tenth Revision, Clinical Modification
IQR: Interquartile range
MAD: Median absolute deviation
OR: Odds ratio
PGS: Polygenic score
SDoH: Social determinants of health.

