## Supplement 1 for "Social Determinants of Health and Alcohol-Associated Hepatitis in the All of Us Research Program"

### eMethods. Additional Methods

#### *Assessment of Demographic Factors*

Age was categorized into 4 groups: 18 to 30, 31 to 45, 46 to 65, and >65 years. Gender was based on self-reported gender identity and categorized as man, woman, or other or unknown. Race was classified as Black, White, or other or unknown, and ethnicity was categorized into 2 groups: Hispanic and non-Hispanic or unknown. Other or unknown race included Asian, Middle Eastern or North African, Native Hawaiian or Other Pacific Islander, more than 1 population, none of these, none indicated, prefer not to answer, and skipped responses; non-Hispanic or unknown ethnicity included not Hispanic, none of these, prefer not to answer, and skipped responses.

#### *Assessment of Comorbidities*

To reduce model complexity and avoid sparse categorization, related conditions were consolidated into 11 categories: HIV, AIDS, cerebrovascular disease, cardiovascular disease, chronic pulmonary disease, dementia, diabetes, malignancy, peptic ulcer disease, chronic kidney disease, and rheumatic disease. Each category entered the multivariable models as a binary indicator. ICD-9-CM and ICD-10-CM codes for each category were adapted from the coding algorithms of Quan et al[1] and Glasheen et al[2] (eTable 2). Cardiovascular disease combined congestive heart failure, myocardial infarction, and peripheral vascular disease; cerebrovascular disease included hemiplegia or paraplegia; diabetes, malignancy, and chronic kidney disease each combined their mild and severe forms. Under the Charlson hierarchy rules, HIV was coded only in the absence of AIDS. Mild and moderate-to-severe liver disease were not included as covariates because they overlap with the outcome. For the baseline-comorbidity sensitivity analysis, the date of the first ICD-9-CM or ICD-10-CM diagnosis in each category was identified with the coding algorithm of Quan et al,[1] and a comorbidity was counted when this date was on or before enrollment. Participants classified as having a comorbidity without a matching dated diagnosis (chronic kidney disease, n = 3085; cerebrovascular disease, n = 148) kept their original classification. Across categories, 5% (AIDS) to 49% (dementia) of participants with a comorbidity had their first recorded diagnosis after enrollment.

#### *Assessment of SDoH*

Insurance coverage was categorized as employer-sponsored insurance, Medicare, Medicaid, other insurance, or no insurance. Participants who answered no to the question on health insurance coverage were classified as having no insurance, and those who answered don’t know, preferred not to answer, or skipped the question were classified as missing. Participants reporting more than 1 type of coverage were assigned in the order employer-sponsored insurance, Medicare, and Medicaid, and other insurance included all remaining types (eg, insurance purchased directly, military health care, Veterans Affairs, or Indian Health Service). Educational attainment was grouped as high school or less, some college (1 to 3 years after high school, including an associate degree or technical school), college graduate, and advanced degree. Annual household income was grouped as <$10,000, $10,000 to $35,000, $35,000 to $100,000 (reference), $100,000 to $150,000, $150,000 to $200,000, and >$200,000. Employment was categorized as employed for wages (reference), self-employed, unemployed (out of work for any length of time or unable to work), homemaker, student, or retired, and participants who selected statuses in more than 1 of these categories formed a separate multiple-status category. Housing was categorized as owned (reference), rented, or other arrangement, and housing stability as stable (reference) or unstable (worried or concerned in the past 6 months about not having a place to live). Other arrangement was a single response option; a follow-up question, which was not analyzed, listed living with family or a friend, on a college campus, in a motel or hotel, in a temporary institution (eg, hospital, rehabilitation center, or drug treatment center), in a group home, nursing home, or other residential facility, in transitional housing, in a shelter, or outside. Insurance and education references were employer-sponsored insurance and college graduate. Missing responses were modeled as a separate category for every SDoH variable. Disability status covered 6 domains: cognitive (serious difficulty concentrating, remembering, or making decisions), hearing (serious difficulty hearing or deafness), mobility (serious difficulty walking or climbing stairs), vision (serious difficulty seeing or blindness), self-care (difficulty dressing or bathing), and independent living (difficulty performing errands alone). Each domain, and an additional indicator of disability in any domain, was coded as yes, no, or missing (reference, no) and evaluated in a separate model. For every disability variable, the missing category also included all participants who enrolled before October 2019 (n = 154,859).

#### *Assessment of Polygenic Scores*

PGS were derived from genome-wide association studies (GWAS) of alcohol-specific outcomes such as AUD diagnosis, alcohol consumption quantity, and problematic drinking patterns.[3–6] Genotyping and quality-control procedures followed the protocols of the All of Us Research Program, and ancestry groups were the categorical genetic ancestry predictions that the program provides with the genomic data.[7] Individual-level PGS were computed as the weighted sum of risk alleles across variants, using variant weights derived from the respective discovery GWAS.[5] Within each ancestry group, scores were centered at the median and divided by the median absolute deviation (MAD) multiplied by 1.4826, and to account for population stratification, the first 3 principal components of genetic ancestry were included as covariates in all PGS-based models. All PGS analyses were conducted separately by ancestry group and restricted to participants with available genomic data. Each PGS was evaluated only in ancestry groups for which it was developed: the Lai 2022 (March) and Lai 2024 scores among participants of European ancestry, the Lai 2022 (July) score among participants of African ancestry, and the Saunders 2022 score, which has ancestry-specific versions, among participants of European and of African ancestry.

##### ***Definition of High-Risk Drinking (AUDIT-C)***

Drinking behavior was assessed using responses collected at the time of enrollment. Participants were first asked whether they had consumed at least 1 alcoholic drink in their lifetime, excluding small tastes or sips. Those reporting lifetime alcohol use were subsequently asked questions equivalent to the 3-item AUDIT-C, which assess alcohol use over the past 12 months across 3 domains: (1) frequency of drinking, (2) typical number of drinks consumed on a drinking day, and (3) frequency of consuming 6 or more drinks on a single occasion.[8] Each item is scored 0 to 4, yielding a total score ranging from 0 to 12, with higher scores indicating greater risk of unhealthy alcohol use. AUD diagnosis was defined by ICD-9-CM codes 303 or 305.0 or ICD-10-CM code F10 recorded in the EHR. Figure 1 includes diagnoses recorded before enrollment; the AUD column of Table 1 and eTable 1 includes diagnoses recorded at any time. For Figure 1B, the proportion of participants at each AUDIT-C score was smoothed with a cubic smoothing spline (R function smooth.spline, smoothing parameter 0.2), with a score of 0 placed at 0.25 and scores of 2 or lower mirrored below 0; the full width at half maximum (FWHM) was measured on the smoothed curve.

To explore the gender-specific AUDIT-C thresholds for discriminating the risk of incident AH, candidate thresholds ranging from 2 to 8 were each evaluated in gender-stratified Cox proportional hazards models with incident AH as the outcome. Each model was adjusted for race, ethnicity, age group, and the 11 comorbidity categories. For each candidate threshold, participants at or above it were classified as having high-risk drinking, and model discrimination was assessed using Harrell’s concordance (C-) statistic, which estimates the proportion of comparable participant pairs in which the participant with the higher model-predicted hazard developed AH earlier.[9] The threshold with the highest apparent C-statistic among the candidates within each gender stratum was selected for subsequent analyses. Of the 41,068 participants (16.2%) without a complete AUDIT-C total score, 26,570 reported never having had an alcoholic drink; the 25,902 of them whose gender was recorded as man or woman were classified as not high-risk. For participants who answered some items, the classification was assigned when it did not depend on the unanswered items, that is, when the answered items already reached the threshold or could not reach it even with the maximum score on every unanswered item (n = 1149). Participants whose drinking risk could still not be determined, together with participants whose gender was recorded as other or unknown, for whom no gender-specific threshold applies (19,058 in total; 7.5%), were modeled as a separate category in all models that included high-risk drinking, except the AUDIT-C complete-case sensitivity analysis; in the gender-stratified threshold analyses, this category included men and women only. In the AUDIT-C complete-case sensitivity analysis, participants whose drinking risk could not be determined or was assigned from partial responses were excluded (eTable 4).

Abbreviations: AH: alcohol-associated hepatitis; AIDS: acquired immunodeficiency syndrome; AUD: alcohol use disorder; AUDIT-C: Alcohol Use Disorders Identification Test–Consumption; EHR: electronic health record; HIV: human immunodeficiency virus; ICD-9-CM: International Classification of Diseases, Ninth Revision, Clinical Modification; ICD-10-CM: International Classification of Diseases, Tenth Revision, Clinical Modification; PGS: polygenic scores; SDoH: social determinants of health.

#### eTable 1. Clinical Cohort Characteristics

#### eTable 1. Clinical Cohort Characteristics

| Characteristics | Cohort (N = 253,432) | With AUD Dx (any time; n = 18,882) | With AH Events (n = 249) |
| --- | --- | --- | --- |
| Age, years, No. (%); median (IQR) | | | |
| All | 253,432 (100.0); 55 (39-66) | 18,882 (100.0); 54 (42-63) | 249 (100.0); 50 (39-56) |
| ≤30 | 33,759 (13.3); 26 (23-28) | 1514 (8.0); 27 (24-29) | <40 (<16.1); 27 (26-29) |
| 31-45 | 53,354 (21.1); 38 (34-42) | 4038 (21.4); 38 (35-42) | 71 (28.5); 39 (36-42) |
| 46-65 | 99,800 (39.4); 57 (52-61) | 9892 (52.4); 56 (52-60) | 136 (54.6); 53 (50-57) |
| >65 | 66,519 (26.2); 72 (69-76) | 3438 (18.2); 71 (68-75) | ≤20 (≤8.0) |
| Gender, No. (%) | | | |
| Women | 153,684 (60.6) | 7055 (37.4) | <100 (<40.2) |
| Men | 93,350 (36.8) | 11,241 (59.5) | 150 (60.2) |
| Other or unknown | 6398 (2.5) | 586 (3.1) | ≤20 (≤8.0) |
| Race, No. (%) | | | |
| Black | 48,673 (19.2) | 5915 (31.3) | 52 (20.9) |
| White | 140,140 (55.3) | 8939 (47.3) | 122 (49.0) |
| Other or unknown | 64,619 (25.5) | 4028 (21.3) | 75 (30.1) |
| Ethnicity, No. (%) | | | |
| Hispanic | 47,574 (18.8) | 2989 (15.8) | 59 (23.7) |
| Not Hispanic or unknown | 205,858 (81.2) | 15,893 (84.2) | 190 (76.3) |
| AUDIT-C, No. (%); median (IQR) | | | |
| Available | 212,364 (83.8); 2 (1-4) | 15,701 (83.2); 4 (1-6) | 211 (84.7); 6 (4-10) |
| At or above standard AUDIT-C screening threshold[a] | 75,047 (29.6); 4 (4-6) | 9033 (47.8); 6 (4-8) | <180 (<72.3); 8 (6-10) |

| Characteristics | Cohort (N = 253,432) | With AUD Dx (any time; n = 18,882) | With AH Events (n = 249) |
| --- | --- | --- | --- |
| High-risk drinking (threshold selected for AH)[b] | 46,356 (18.3); 5 (4-6) | 7331 (38.8); 7 (5-9) | 164 (65.9); 8 (6-10) |

Note: Counts of 20 or fewer are shown as ≤20, without the median (IQR). So that these counts cannot be calculated by subtracting the other cells from the column total, some larger counts in the same category are also shown as upper bounds (eg, <180). Both follow the All of Us Data and Statistics Dissemination Policy. [a]Standard AUDIT-C screening threshold: men ≥4, women ≥3. [b]Threshold selected for AH in this cohort: men ≥5, women ≥4. Lifetime abstainers were classified as not high-risk; drinking risk could not be determined for 19,058 participants (7.5%), who were modeled as a separate category (eMethods).

Abbreviations: AH: alcohol-associated hepatitis; AUD: alcohol use disorder; AUDIT-C: Alcohol Use Disorders Identification Test–Consumption; Dx: diagnosis; IQR: interquartile range.

#### eTable 2. Comorbidity Code Sets

##### eTable 2. ICD-9-CM and ICD-10-CM Codes for the 11 Comorbidity Categories

| Category and Charlson condition | ICD-9-CM codes | ICD-10-CM codes |
| --- | --- | --- |
| HIV | 042.x | B20.x |
| AIDS | 042.x plus any of: 112.x, 180.x, 114.x, 117.5, 007.4, 078.5, 348.3x, 054.x, 115.x, 007.2, 176.x, 200-209, 031.x, 010-018, 136.3, V12.61, 046.3, 003.1, 130.x, 799.4 | B20.x plus any of: B37.x, C53.x, B38.x, B45.x, A07.2, B25.x, G93.4x, B00, B39.x, A07.3, C46.x, C81-C96, A31.x, A15-A19, B59, Z87.01, A81.2, A02.1, B58.x, R64 |
| Cerebrovascular disease | | |
| Cerebrovascular disease | 362.34, 430.x, 431.x, 432.x, 433.x, 434.x, 435.x, 436.x, 437.x, 438.x | G45.x, G46.x, H34.0x, I60.x, I61.x, I62.x, I63.x, I64.x, I65.x, I66.x, I67.x, I68.x, I69.x |
| Hemiplegia or paraplegia | 334.1, 342.x, 343.x, 344.0-344.6, 344.9 | G04.1, G11.4, G80.1, G80.2, G81.x, G82.x, G83.0-G83.4, G83.9 |
| Cardiovascular disease | | |
| Myocardial infarction | 410.x, 412.x | I21.x, I22.x, I25.2 |
| Congestive heart failure | 398.91, 402.01, 402.11, 402.91, 404.01, 404.03, 404.11, 404.13, 404.91, 404.93, 425.4, 425.5, 425.6, 425.7, 425.8, 425.9, 428.x | I09.9, I11.0, I13.0, I13.2, I25.5, I42.0, I42.5, I42.6, I42.7, I42.8, I42.9, I43.x, I50.x, P29.0 |
| Peripheral vascular disease | 093.0, 440.x, 441.x, 443.1-443.9, 557.1, 557.9, V43.4 | I70.x, I71.x, I73.1, I73.8, I73.9, I77.1, I79.0, I79.2, K55.1, K55.8, K55.9, Z95.8, Z95.9 |
| Chronic pulmonary disease | 416.8, 416.9, 490-505, 506.4, 508.1, 508.8 | I27.8, I27.9, J40.x, J41.x, J42.x, J43.x, J44.x, J45.x, J46.x, J47.x, J60.x, J61.x, J62.x, J63.x, J64.x, J65.x, J66.x, J67.x, J68.4, J70.1, J70.3 |
| Dementia | 290.x, 294.1x, 331.2 | F00-F03, F05.1, G30.x, G31.1 |
| Diabetes | | |
| Without chronic complications | 250.0x-250.3x, 250.8x, 250.9x | E10, E11, and E13 with fourth characters .0x, .1x, .6x, .8x, .9x |
| With chronic complications | 250.4, 250.5, 250.6, 250.7 | E10, E11, and E13 with fourth characters .2, .3, .4, .5, .7 |
| Malignancy | | |
| Any malignancy, including lymphoma and leukemia, except nonmelanoma skin cancer | 14x.x, 15x.x, 16x.x, 170.x, 171.x, 172.x, 174.x, 175.x, 176.x, 179.x, 18x.x, 190.x, 191.x, 192.x, 193.x, 194.x, 195.x, 199.1, 200.x, 201.x, 202.x, 203.x, 204.x, 205.x, 206.x, 207.x, 208.x, 238.6 | C0x.x, C1x.x, C2x.x, C30.x, C31.x, C32.x, C33.x, C34.x, C37.x, C38.x, C39.x, C40.x, C41.x, C43.x, C45.x, C46.x, C47.x, C48.x, C49.x, C50.x, C51-56.x, C60-63.x, C76.x, C80.1, C81.x, C82.x, C83.x, C84.x, C85.x, C88.x, C9x.x |
| Metastatic solid tumor | 196.x, 197.x, 198.x, 199.0 | C77.x, C78.x, C79.x, C80.0, C80.2 |
| Peptic ulcer disease | 531.x, 532.x, 533.x, 534.x | K25.x, K26.x, K27.x, K28.x |
| Chronic kidney disease | | |
| Mild or moderate | 403.00, 403.10, 403.90, 404.00, 404.01, 404.10, 404.11, 404.90, 404.91, 584.x, 585.6, 589.x | I12.9, I13.0, I13.10, N03.x, N05.x, N18.1, N18.2, N18.3, N18.4, N18.9, Z49.0x |
| Severe | 403.01, 403.11, 403.91, 404.02, 404.03, 404.12, 404.13, 404.92, 404.93, 582.x, 583.0-583.7, 585.5, | I12.0, I13.11, I13.2, N18.5, N18.6, N19.x, N25.0, Z49.x, Z94.0, Z99.2 |

| Category and Charlson condition | ICD-9-CM codes | ICD-10-CM codes |
| --- | --- | --- |
| | 585.6, 586.x, 588.0, V42.0, V45.1x, V56.x | |
| Rheumatic disease | 446.5, 710.0, 710.1, 710.2, 710.3, 710.4, 714.0, 714.1, 714.2, 714.8x, 725.x | M05.x, M06.x, M31.5, M32.x, M33.x, M34.x, M35.1, M35.3, M36.0 |

Note: Codes are those used in the analysis, adapted from the coding algorithms of Quan et al[1] and Glasheen et al[2] and regrouped into the 11 categories used in this study (eMethods); “.x” denotes any further digits, and a recorded code was counted when it began with a listed code. Codes for mild and moderate-to-severe liver disease were not used because these conditions overlap with the outcome. In the main analyses, a comorbidity was present if any listed code was recorded at any time in the EHR (HIV and AIDS as described in the eMethods); in the baseline-comorbidity sensitivity analysis, the date of the first diagnosis in each category was identified with the coding algorithm of Quan et al[1] (eMethods; eTable 5).

Abbreviations: AIDS: acquired immunodeficiency syndrome; EHR: electronic health record; HIV: human immunodeficiency virus; ICD-9-CM: International Classification of Diseases, Ninth Revision, Clinical Modification; ICD-10-CM: International Classification of Diseases, Tenth Revision, Clinical Modification.

#### eTable 3. FDR-Corrected Associations

##### eTable 3. Benjamini-Hochberg False Discovery Rate q Values for Associations of Social Determinants of Health and AUD-Related Polygenic Scores With Incident Alcohol-Associated Hepatitis

| Characteristic | aHR (95% CI) | P value | FDR q value |
|---|---|---|---|
| **Social determinants of health (each added separately to the base model; 27 tests)** | | | |
| Health insurance (ref: employer-sponsored) | | | |
| Medicare | 2.20 (1.26-3.86) | .006 | .01 |
| Medicaid | 4.36 (2.83-6.70) | <.001 | <.001 |
| No insurance | 4.05 (2.35-6.96) | <.001 | <.001 |
| Other | 2.38 (1.52-3.73) | <.001 | <.001 |
| Disability (ref: none in that domain) | | | |
| Any disability | 1.20 (0.71-2.03) | .49 | .60 |
| Vision | 1.33 (0.57-3.10) | .51 | .60 |
| Hearing | 1.00 (0.36-2.77) | 1.00 | 1.00 |
| Mobility | 1.49 (0.83-2.67) | .18 | .25 |
| Self-care | 2.85 (1.43-5.66) | .003 | .006 |
| Independent living | 2.62 (1.41-4.88) | .002 | .006 |
| Cognition | 1.02 (0.50-2.08) | .95 | .99 |
| Employment (ref: employed) | | | |
| Self-employed | 1.36 (0.72-2.56) | .34 | .44 |
| Unemployed | 3.02 (2.13-4.28) | <.001 | <.001 |
| Homemaker | 2.91 (1.41-5.99) | .004 | .008 |
| Student | 0.90 (0.21-3.78) | .88 | .95 |
| Retired | 0.88 (0.46-1.68) | .70 | .79 |
| Annual household income (ref: $35,000-$100,000) | | | |
| <$10,000 | 3.97 (2.63-5.98) | <.001 | <.001 |
| $10,000-$35,000 | 1.88 (1.21-2.92) | .005 | .009 |

| Characteristic | aHR (95% CI) | P value | FDR q value |
|---|---|---|---|
| $100,000-$150,000 | 0.36 (0.14-0.91) | .03 | .051 |
| $150,000-$200,000 | 0.14 (0.02-1.01) | .052 | .08 |
| >$200,000 | 0.17 (0.04-0.71) | .01 | .03 |
| Housing (ref: owner) | | | |
| Renter | 3.70 (2.45-5.57) | <.001 | <.001 |
| Other arrangement | 6.89 (4.44-10.68) | <.001 | <.001 |
| Housing stability (ref: stable) | | | |
| Unstable | 2.43 (1.86-3.16) | <.001 | <.001 |
| Education (ref: college graduate) | | | |
| High school or less | 3.25 (2.08-5.09) | <.001 | <.001 |
| Some college | 2.17 (1.36-3.45) | .001 | .003 |
| Advanced degree | 0.64 (0.33-1.23) | .18 | .25 |
| **AUD-related polygenic scores, per 1-unit increase in scaled score (ancestry-stratified models; 5 tests)** | | | |
| Lai 2024 | | | |
| European ancestry | 1.46 (1.16-1.84) | .001 | .006 |
| Lai 2022 (March) | | | |
| European ancestry | 1.30 (1.04-1.63) | .02 | .06 |
| Lai 2022 (July) | | | |
| African ancestry | 1.05 (0.76-1.44) | .77 | .87 |
| Saunders 2022 | | | |
| European ancestry | 0.98 (0.78-1.23) | .87 | .87 |
| African ancestry | 1.08 (0.78-1.48) | .65 | .87 |

Note: q values were computed with the Benjamini-Hochberg procedure separately for the 27 SDoH estimates (Figure 2; each SDoH variable added to the base model, missing and multiple employment status categories not included) and the 5 PGS estimates (Figure 4; ancestry-stratified models adjusted for age, gender, and the first 3 ancestry principal components). Scaled score = (score − median)/(median absolute deviation × 1.4826), within each ancestry group.

Abbreviations: aHR: adjusted hazard ratio; AUD: alcohol use disorder; CI: confidence interval; FDR: false discovery rate; PGS: polygenic score; SDoH: social determinants of health.

#### eTable 4. AUDIT-C Complete-Case Sensitivity Analysis

##### eTable 4. Associations With Incident Alcohol-Associated Hepatitis in the Main Analysis and in a Complete-Case Analysis of AUDIT-C Responses

| Characteristic | Main analysis, aHR (95% CI) | Complete case, aHR (95% CI) |
| --- | --- | --- |
| Drinking (ref: not high-risk) | | |
| High-risk drinking | 13.06 (9.56-17.84) | 12.77 (9.32-17.51) |
| Health insurance (ref: employer-sponsored) | | |
| Medicare | 2.20 (1.26-3.86) | 2.04 (1.11-3.75) |
| Medicaid | 4.36 (2.83-6.70) | 4.28 (2.72-6.72) |
| No insurance | 4.05 (2.35-6.96) | 3.66 (2.04-6.56) |
| Other | 2.38 (1.52-3.73) | 2.47 (1.55-3.93) |
| Disability (ref: none in that domain) | | |
| Any disability | 1.20 (0.71-2.03) | 1.26 (0.71-2.23) |
| Vision | 1.33 (0.57-3.10) | 1.05 (0.38-2.94) |
| Hearing | 1.00 (0.36-2.77) | 0.61 (0.15-2.51) |
| Mobility | 1.49 (0.83-2.67) | 1.52 (0.80-2.90) |
| Self-care | 2.85 (1.43-5.66) | 2.73 (1.27-5.86) |
| Independent living | 2.62 (1.41-4.88) | 2.73 (1.39-5.35) |
| Cognition | 1.02 (0.50-2.08) | 0.96 (0.43-2.13) |
| Employment (ref: employed) | | |
| Self-employed | 1.36 (0.72-2.56) | 1.41 (0.73-2.72) |
| Unemployed | 3.02 (2.13-4.28) | 3.02 (2.10-4.37) |
| Homemaker | 2.91 (1.41-5.99) | 3.02 (1.41-6.50) |
| Student | 0.90 (0.21-3.78) | 1.11 (0.26-4.70) |
| Retired | 0.88 (0.46-1.68) | 0.97 (0.49-1.94) |
| Annual household income (ref: $35,000-$100,000) | | |
| <$10,000 | 3.97 (2.63-5.98) | 3.71 (2.43-5.68) |

| Characteristic | Main analysis, aHR (95% CI) | Complete case, aHR (95% CI) |
| --- | --- | --- |
| $10,000-$35,000 | 1.88 (1.21-2.92) | 1.69 (1.07-2.68) |
| $100,000-$150,000 | 0.36 (0.14-0.91) | 0.35 (0.14-0.91) |
| $150,000-$200,000 | 0.14 (0.02-1.01) | 0.13 (0.02-0.99) |
| >$200,000 | 0.17 (0.04-0.71) | 0.17 (0.04-0.69) |
| Housing (ref: owner) | | |
| Renter | 3.70 (2.45-5.57) | 3.71 (2.40-5.71) |
| Other arrangement | 6.89 (4.44-10.68) | 7.04 (4.43-11.17) |
| Housing stability (ref: stable) | | |
| Unstable | 2.43 (1.86-3.16) | 2.34 (1.76-3.12) |
| Education (ref: college graduate) | | |
| High school or less | 3.25 (2.08-5.09) | 3.43 (2.11-5.59) |
| Some college | 2.17 (1.36-3.45) | 2.42 (1.47-4.00) |
| Advanced degree | 0.64 (0.33-1.23) | 0.69 (0.34-1.38) |
| Enrollment period (ref: 2018 or earlier) | | |
| 2019, January-June | 1.16 (0.83-1.62) | 1.18 (0.82-1.69) |
| 2019, July-December | 1.16 (0.81-1.64) | 1.15 (0.78-1.68) |
| 2020, January-June | 0.90 (0.52-1.58) | 0.84 (0.45-1.57) |
| 2020, July-December | 0.62 (0.09-4.50) | 0.72 (0.10-5.20) |
| 2021, January-June | 1.80 (0.82-3.97) | 1.86 (0.79-4.37) |
| 2021, July-December | 2.33 (1.24-4.40) | 2.50 (1.28-4.87) |
| 2022, January-June | 3.28 (1.57-6.85) | 2.87 (1.26-6.57) |

Note: Main analysis: 253,432 participants and 249 incident AH events; participants whose drinking risk could not be determined were modeled as a separate category. Complete-case analysis: 233,225 participants and 211 events; participants without a complete AUDIT-C response, other than lifetime abstainers, and participants whose gender was recorded as other or unknown were excluded. High-risk drinking was defined as an AUDIT-C score ≥5 for men or ≥4 for women; the reference group includes lifetime abstainers. High-risk drinking estimates are from the base model. Each SDoH variable and the enrollment period were added separately to the base model.

Abbreviations: AH: alcohol-associated hepatitis; aHR: adjusted hazard ratio; AUDIT-C: Alcohol Use Disorders Identification Test–Consumption; CI: confidence interval; SDoH: social determinants of health.

#### eTable 5. Baseline-Comorbidity Sensitivity Analysis

##### eTable 5. Associations With Incident Alcohol-Associated Hepatitis With Comorbidities Restricted to Diagnoses Recorded on or Before Enrollment

| Characteristic | Main analysis, aHR (95% CI) | Baseline comorbidities, aHR (95% CI) |
| --- | --- | --- |
| Drinking (ref: not high-risk) | | |
| High-risk drinking | 13.06 (9.56-17.84) | 11.93 (8.74-16.26) |
| Health insurance (ref: employer-sponsored) | | |
| Medicare | 2.20 (1.26-3.86) | 2.70 (1.53-4.75) |
| Medicaid | 4.36 (2.83-6.70) | 4.85 (3.16-7.45) |
| No insurance | 4.05 (2.35-6.96) | 4.10 (2.38-7.06) |
| Other | 2.38 (1.52-3.73) | 2.57 (1.64-4.03) |
| Disability (ref: none in that domain) | | |
| Any disability | 1.20 (0.71-2.03) | 1.38 (0.82-2.34) |
| Vision | 1.33 (0.57-3.10) | 1.47 (0.63-3.45) |
| Hearing | 1.00 (0.36-2.77) | 1.08 (0.39-3.00) |
| Mobility | 1.49 (0.83-2.67) | 1.81 (1.01-3.25) |
| Self-care | 2.85 (1.43-5.66) | 3.42 (1.72-6.79) |
| Independent living | 2.62 (1.41-4.88) | 3.05 (1.64-5.67) |
| Cognition | 1.02 (0.50-2.08) | 1.11 (0.55-2.27) |
| Employment (ref: employed) | | |
| Self-employed | 1.36 (0.72-2.56) | 1.40 (0.74-2.63) |
| Unemployed | 3.02 (2.13-4.28) | 3.56 (2.52-5.01) |
| Homemaker | 2.91 (1.41-5.99) | 3.03 (1.47-6.24) |
| Student | 0.90 (0.21-3.78) | 0.95 (0.22-3.99) |
| Retired | 0.88 (0.46-1.68) | 0.97 (0.51-1.87) |
| Annual household income (ref: $35,000-$100,000) | | |
| <$10,000 | 3.97 (2.63-5.98) | 4.18 (2.77-6.30) |

| Characteristic | Main analysis, aHR (95% CI) | Baseline comorbidities, aHR (95% CI) |
| --- | --- | --- |
| $10,000-$35,000 | 1.88 (1.21-2.92) | 2.08 (1.34-3.22) |
| $100,000-$150,000 | 0.36 (0.14-0.91) | 0.34 (0.13-0.87) |
| $150,000-$200,000 | 0.14 (0.02-1.01) | 0.13 (0.02-0.94) |
| >$200,000 | 0.17 (0.04-0.71) | 0.16 (0.04-0.65) |
| Housing (ref: owner) | | |
| Renter | 3.70 (2.45-5.57) | 4.15 (2.76-6.24) |
| Other arrangement | 6.89 (4.44-10.68) | 7.36 (4.75-11.42) |
| Housing stability (ref: stable) | | |
| Unstable | 2.43 (1.86-3.16) | 2.47 (1.90-3.23) |
| Education (ref: college graduate) | | |
| High school or less | 3.25 (2.08-5.09) | 3.57 (2.28-5.58) |
| Some college | 2.17 (1.36-3.45) | 2.33 (1.47-3.71) |
| Advanced degree | 0.64 (0.33-1.23) | 0.62 (0.32-1.19) |
| Enrollment period (ref: 2018 or earlier) | | |
| 2019, January-June | 1.16 (0.83-1.62) | 1.14 (0.81-1.59) |
| 2019, July-December | 1.16 (0.81-1.64) | 1.11 (0.78-1.58) |
| 2020, January-June | 0.90 (0.52-1.58) | 0.86 (0.49-1.50) |
| 2020, July-December | 0.62 (0.09-4.50) | 0.56 (0.08-4.04) |
| 2021, January-June | 1.80 (0.82-3.97) | 1.61 (0.73-3.54) |
| 2021, July-December | 2.33 (1.24-4.40) | 2.13 (1.13-4.02) |
| 2022, January-June | 3.28 (1.57-6.85) | 2.85 (1.36-5.95) |
| Age, years (ref: 18-30) | | |
| 31-45 | 2.00 (1.23-3.23) | 2.18 (1.35-3.52) |
| 46-65 | 1.63 (1.02-2.63) | 2.25 (1.41-3.58) |
| >65 | 0.33 (0.17-0.64) | 0.57 (0.30-1.08) |
| Comorbidities (base model; ref: absent) | | |

| Characteristic | Main analysis, aHR (95% CI) | Baseline comorbidities, aHR (95% CI) |
| --- | --- | --- |
| HIV | 1.05 (0.39-2.84) | 0.30 (0.04-2.15) |
| AIDS | 1.59 (0.74-3.44) | 1.88 (0.82-4.32) |
| Cerebrovascular disease | 1.50 (1.06-2.14) | 1.65 (1.08-2.51) |
| Cardiovascular disease | 1.94 (1.39-2.71) | 1.30 (0.87-1.94) |
| Chronic pulmonary disease | 1.17 (0.88-1.54) | 1.17 (0.86-1.58) |
| Dementia | 1.75 (0.76-4.03) | 0.69 (0.09-4.97) |
| Diabetes | 1.08 (0.78-1.48) | 0.98 (0.68-1.41) |
| Malignancy | 0.99 (0.68-1.45) | 0.71 (0.43-1.16) |
| Peptic ulcer disease | 4.04 (2.80-5.84) | 2.20 (1.26-3.85) |
| Chronic kidney disease | 1.69 (1.17-2.43) | 1.37 (0.86-2.17) |
| Rheumatic disease | 0.82 (0.45-1.49) | 1.01 (0.51-1.99) |

Note: Both columns: 253,432 participants and 249 incident AH events, with follow-up censored at recorded death. Main analysis: comorbidities recorded at any time. Baseline comorbidities: each comorbidity counted when its first diagnosis was recorded on or before enrollment (eMethods). High-risk drinking was defined as an AUDIT-C score ≥5 for men or ≥4 for women; the reference group includes lifetime abstainers. Each SDoH variable and the enrollment period were added separately to the base model; age, high-risk drinking, and comorbidity estimates are from the base model.

Abbreviations: AH: alcohol-associated hepatitis; AIDS: acquired immunodeficiency syndrome; aHR: adjusted hazard ratio; AUDIT-C: Alcohol Use Disorders Identification Test–Consumption; CI: confidence interval; HIV: human immunodeficiency virus; SDoH: social determinants of health.

#### eTable 6. Unadjusted and Adjusted Associations

##### eTable 6. Unadjusted and Adjusted Associations With Incident Alcohol-Associated Hepatitis

| Characteristic | Unadjusted HR (95% CI) | Adjusted HR (95% CI) |
| --- | --- | --- |
| Drinking (ref: not high-risk) | | |
| High-risk drinking | 11.95 (8.80-16.21) | 13.06 (9.56-17.84) |
| Risk not determined | 5.33 (3.42-8.32) | 5.16 (3.11-8.55) |
| Health insurance (ref: employer-sponsored) | | |
| Medicare | 1.48 (0.88-2.47) | 2.20 (1.26-3.86) |
| Medicaid | 5.13 (3.40-7.73) | 4.36 (2.83-6.70) |
| No insurance | 4.86 (2.87-8.22) | 4.05 (2.35-6.96) |
| Other | 2.54 (1.63-3.97) | 2.38 (1.52-3.73) |
| Missing | 3.99 (2.08-7.65) | 3.57 (1.75-7.27) |
| Disability (ref: none in that domain) | | |
| Any disability | 1.48 (0.88-2.48) | 1.20 (0.71-2.03) |
| Vision | 1.66 (0.72-3.86) | 1.33 (0.57-3.10) |
| Hearing | 0.94 (0.34-2.59) | 1.00 (0.36-2.77) |
| Mobility | 1.91 (1.08-3.39) | 1.49 (0.83-2.67) |
| Self-care | 4.02 (2.04-7.93) | 2.85 (1.43-5.66) |
| Independent living | 3.30 (1.78-6.09) | 2.62 (1.41-4.88) |
| Cognition | 1.43 (0.70-2.91) | 1.02 (0.50-2.08) |
| Employment (ref: employed) | | |
| Self-employed | 1.48 (0.79-2.78) | 1.36 (0.72-2.56) |
| Unemployed | 3.81 (2.75-5.27) | 3.02 (2.13-4.28) |
| Homemaker | 1.68 (0.83-3.42) | 2.91 (1.41-5.99) |
| Student | 0.68 (0.17-2.81) | 0.90 (0.21-3.78) |
| Retired | 0.54 (0.31-0.93) | 0.88 (0.46-1.68) |
| Multiple statuses | 1.18 (0.63-2.21) | 1.39 (0.74-2.62) |

| Characteristic | Unadjusted HR (95% CI) | Adjusted HR (95% CI) |
| --- | --- | --- |
| Missing | 4.16 (2.55-6.80) | 4.55 (2.66-7.79) |
| Annual household income (ref: $35,000-$100,000) | | |
| <$10,000 | 4.91 (3.32-7.25) | 3.97 (2.63-5.98) |
| $10,000-$35,000 | 2.02 (1.31-3.11) | 1.88 (1.21-2.92) |
| $100,000-$150,000 | 0.40 (0.16-1.03) | 0.36 (0.14-0.91) |
| $150,000-$200,000 | 0.18 (0.02-1.30) | 0.14 (0.02-1.01) |
| >$200,000 | 0.25 (0.06-1.04) | 0.17 (0.04-0.71) |
| Missing | 2.02 (1.32-3.09) | 2.04 (1.31-3.17) |
| Housing (ref: owner) | | |
| Renter | 4.16 (2.84-6.11) | 3.70 (2.45-5.57) |
| Other arrangement | 8.98 (5.92-13.63) | 6.89 (4.44-10.68) |
| Missing | 6.37 (3.76-10.77) | 5.41 (3.05-9.58) |
| Housing stability (ref: stable) | | |
| Unstable | 3.72 (2.89-4.79) | 2.43 (1.86-3.16) |
| Missing | 1.53 (0.67-3.46) | 1.09 (0.44-2.68) |
| Education (ref: college graduate) | | |
| High school or less | 3.83 (2.50-5.87) | 3.25 (2.08-5.09) |
| Some college | 2.25 (1.42-3.56) | 2.17 (1.36-3.45) |
| Advanced degree | 0.60 (0.31-1.16) | 0.64 (0.33-1.23) |
| Missing | 2.49 (1.16-5.34) | 1.84 (0.80-4.24) |
| Enrollment period (ref: 2018 or earlier) | | |
| 2019, January-June | 1.09 (0.78-1.52) | 1.16 (0.83-1.62) |
| 2019, July-December | 1.11 (0.78-1.57) | 1.16 (0.81-1.64) |
| 2020, January-June | 0.81 (0.46-1.41) | 0.90 (0.52-1.58) |
| 2020, July-December | 0.48 (0.07-3.43) | 0.62 (0.09-4.50) |
| 2021, January-June | 1.44 (0.66-3.17) | 1.80 (0.82-3.97) |

| Characteristic | Unadjusted HR (95% CI) | Adjusted HR (95% CI) |
| --- | --- | --- |
| 2021, July-December | 1.94 (1.03-3.66) | 2.33 (1.24-4.40) |
| 2022, January-June | 2.49 (1.19-5.19) | 3.28 (1.57-6.85) |

Note: Both columns: 253,432 participants and 249 incident AH events. Unadjusted: Cox models containing only the listed variable. Adjusted: main analysis, with high-risk drinking from the base model and each SDoH variable and the enrollment period added separately to the base model. High-risk drinking was defined as an AUDIT-C score ≥5 for men or ≥4 for women; the reference group includes lifetime abstainers. For the 7 disability variables, the missing category is not shown. Its HRs ranged from 0.89 to 1.02 unadjusted and from 0.80 to 0.91 adjusted, and most participants in this category enrolled before the disability questions were introduced.

Abbreviations: AH: alcohol-associated hepatitis; AUDIT-C: Alcohol Use Disorders Identification Test–Consumption; CI: confidence interval; HR: hazard ratio; SDoH: social determinants of health.

#### eFigure 1. Flow Diagram of Study Participants

##### eFigure 1. Study Participant Selection Flowchart for the Clinical and Clinicogenomic Cohorts.

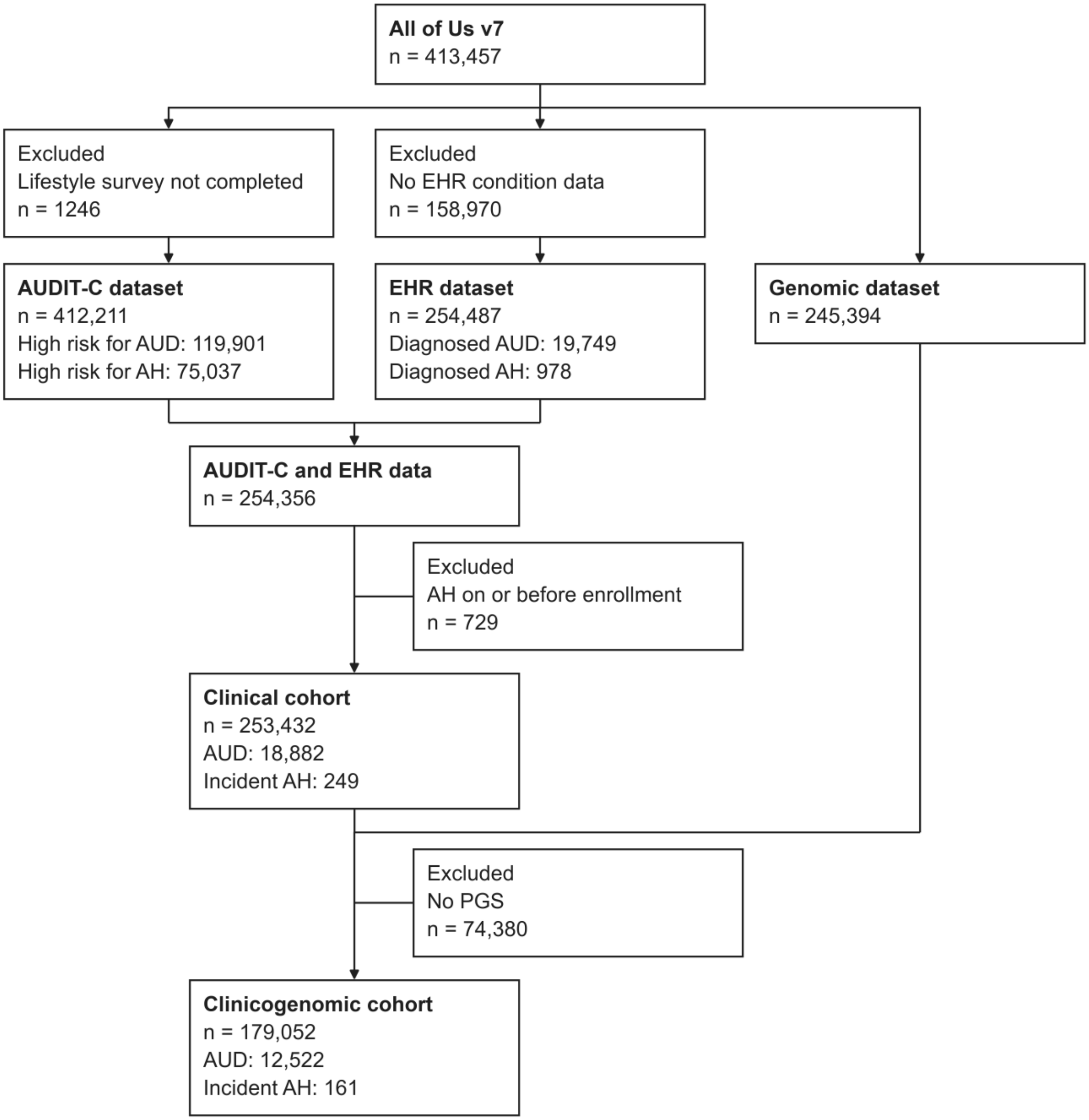

The flowchart shows the exclusions used to derive the clinical cohort (n = 253,432) from the All of Us Research Program, based on completion of the lifestyle survey containing the AUDIT-C questions, availability of electronic health record data, and absence of AH on or before enrollment, and the clinicogenomic cohort (n = 179,052), which was restricted to participants with available genomic data for polygenic score analyses. In the AUDIT-C dataset, “High risk for AUD” denotes an AUDIT-C score at or above the standard screening thresholds (≥4 for men and ≥3 for women), and “High risk for AH” denotes a score at or above the thresholds selected in this study (≥5 for men and ≥4 for women).

Abbreviations: AH: alcohol-associated hepatitis; AUD: alcohol use disorder; AUDIT-C: Alcohol Use Disorders Identification Test–Consumption; EHR: electronic health record; PGS: polygenic score.

### eFigure 2. Base Model Associations With Incident AH

#### eFigure 2. Multivariable Associations of Demographic Characteristics, Drinking Behavior, and Comorbidities With Incident Alcohol-Associated Hepatitis: Base Model Forest Plot.

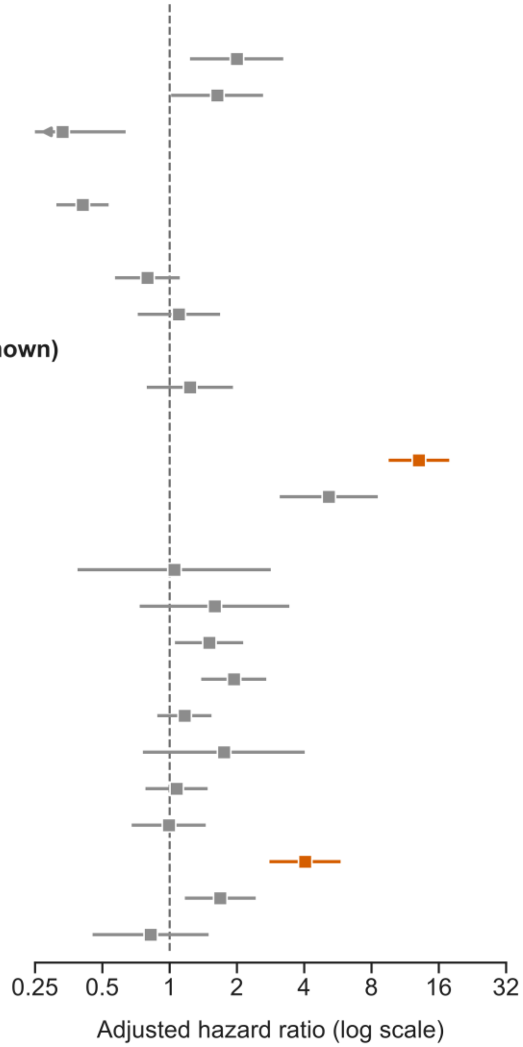

| | aHR (95% CI) | *P* |
| --- | --- | --- |
| **Age, years (ref: 18-30)** | | |
| 31-45 | 2.00 (1.23-3.23) | .005 |
| 46-65 | 1.63 (1.02-2.63) | .04 |
| >65 | 0.33 (0.17-0.64) | <.001 |
| **Gender (ref: men)** | | |
| Women | 0.41 (0.31-0.53) | <.001 |
| **Race (ref: White)** | | |
| Black | 0.80 (0.57-1.11) | .18 |
| Other or unknown | 1.10 (0.72-1.68) | .66 |
| **Ethnicity (ref: non-Hispanic or unknown)** | | |
| Hispanic | 1.23 (0.79-1.92) | .35 |
| **Drinking (ref: not high-risk)** | | |
| High-risk drinking | 13.06 (9.56-17.84) | <.001 |
| Drinking risk not determined | 5.16 (3.11-8.55) | <.001 |
| **Comorbidities (ref: absent)** | | |
| HIV | 1.05 (0.39-2.84) | .92 |
| AIDS | 1.59 (0.74-3.44) | .24 |
| Cerebrovascular disease | 1.50 (1.06-2.14) | .02 |
| Cardiovascular disease | 1.94 (1.39-2.71) | <.001 |
| Chronic pulmonary disease | 1.17 (0.88-1.54) | .28 |
| Dementia | 1.75 (0.76-4.03) | .19 |
| Diabetes | 1.08 (0.78-1.48) | .66 |
| Malignancy | 0.99 (0.68-1.45) | .97 |
| Peptic ulcer disease | 4.04 (2.80-5.84) | <.001 |
| Chronic kidney disease | 1.69 (1.17-2.43) | .005 |
| Rheumatic disease | 0.82 (0.45-1.49) | .52 |

Forest plot displaying adjusted hazard ratios (aHRs) and 95% confidence intervals (CIs) from the multivariable Cox proportional hazards base model. Variables included age category, gender, race, ethnicity, high-risk drinking (defined by gender-specific AUDIT-C thresholds, with participants whose drinking risk could not be determined as a separate category), and binary indicators for each of the 11 comorbidity categories. The reference group for each categorical variable is indicated on the plot; the other or unknown gender category was included in the model but is not shown. Estimates with a higher hazard of AH that are reported in the text are shown in orange, and all other estimates, regardless of statistical significance, are shown in gray. Arrowheads indicate CIs that extend beyond the axis range. Estimates to the right of the null line (aHR = 1.0) indicate increased risk of incident AH; estimates to the left indicate decreased risk.

Abbreviations: AH: alcohol-associated hepatitis; AIDS: acquired immunodeficiency syndrome; aHR: adjusted hazard ratio; AUDIT-C: Alcohol Use Disorders Identification Test–Consumption; CI: confidence interval; HIV: human immunodeficiency virus.
